# Integrative prediction of ALS survival through tabular foundation model adaptation

**DOI:** 10.64898/2026.12.25.26371459

**Authors:** Yurui Chen, Marcel Weinreich, Andrew Strange, Hadar Klimovski, Iddo Magen, Yining Wang, Aoxing Liu, Peng Gao, Eran Hornstein, Pamela J. Shaw, Johnathan Cooper-Knock, Sai Zhang

## Abstract

Accurate survival prediction in amyotrophic lateral sclerosis (ALS) remains challenging owing to substantial heterogeneity in disease progression and limited generalizability of existing prognostic models. Here we present PORTALS, a survival-adapted tabular foundation model integrating clinical features and plasma proteomics for individualized ALS survival prediction. Developed in our newly established ALS cohort and externally validated in three independent cohorts comprising 714 patients in total, PORTALS outperformed conventional prognostic models, improving the concordance index (*C*-index) by 4.6–9.6% and reducing the integrated Brier score (IBS) by up to 10.6%. Notably, among patients with similar risk estimates based on clinical features and neurofilament light chain (NfL) but substantially different survival outcomes, incorporating additional proteins increased the odds of correctly ranking survival risk by 1.3- to 1.9-fold, highlighting their prognostic value beyond established predictors. Cross-platform proteomic translation enabled PORTALS to generalize across Olink, SomaScan and mass spectrometry technologies. Biological characterization of PORTALS-prioritized proteins highlighted ALS-relevant cellular and molecular pathways, while a proteomic aging clock revealed associations between age-related molecular variation and survival. Furthermore, integrating multiple cohorts revealed a positive scaling relationship between training sample size and prognostic performance, suggesting the potential of larger, harmonized datasets to further improve prediction. Together, these findings establish PORTALS as a generalizable and scalable framework for proteomics-informed ALS survival prediction, advancing individualized prognostic assessment and clinical trial stratification.

## Introduction

Amyotrophic lateral sclerosis (ALS) is a fatal neurodegenerative disease characterized by progressive motor neuron degeneration, ultimately leading to respiratory failure and death. Despite a median survival of 20–48 months, disease progression varies substantially among patients, with 10–20% surviving for more than a decade^1^. This heterogeneity persists even among individuals carrying the same pathogenic mutation^2^, underscoring the limitations of genetic markers alone for predicting individual prognosis. Accurate survival prediction is essential for guiding individualized disease management and optimizing patient stratification in clinical trials ^3^. Established prognostic models, such as ENCALS, integrate age at symptom onset, respiratory function, functional decline and other clinical characteristics to estimate survival^4,5^. Although these models provide valuable prognostic information, molecular biomarkers may capture complementary biological variation not fully reflected in clinical measurements^6,7^.

Plasma proteomics enables the simultaneous measurement of thousands of circulating proteins from a single blood sample and has emerged as a powerful approach for biomarker discovery and disease prediction across diverse complex diseases^8–11^, including ALS^12–14^. Several circulating proteins have demonstrated prognostic relevance in ALS, most notably neurofilament light chain (NfL), an established biomarker whose elevated levels are associated with faster functional decline and shorter survival^15^. Elevated plasma osteopontin (SPP1) has also been associated with shorter survival across ALS cohorts^7,16^. Beyond these prognostic markers, additional circulating proteins have been identified that distinguish patients with ALS from controls^12,14^ or predict phenoconversion from presymptomatic to clinically manifest disease^13^. Together, these findings highlight the potential of plasma proteomics to capture diverse molecular signals associated with ALS onset and progression.

Recent studies have begun integrating selected circulating proteins with clinical features to predict survival in ALS^17,18^. However, these approaches have largely relied on conventional statistical methods, and their predictive performance and generalizability remain limited. In particular, whether composite modeling of clinical features and multidimensional proteomic profiles can improve individualized survival prediction beyond established clinical predictors and NfL remains unclear. Addressing this question is especially important for patients whose survival outcomes are difficult to distinguish using existing prognostic markers. Two major challenges further hinder the development of generalizable proteomics-based survival prediction models. First, ALS cohorts have been profiled using different proteomic technologies, including Olink^17^, SomaScan^19^ and mass spectrometry (MS)^18^, which differ in protein coverage and can yield discordant measurements even for shared targets^20^. These platform-specific differences complicate model transfer and the integration of datasets across cohorts^21,22^. Second, the relatively small sample sizes of ALS cohorts, coupled with the high dimensionality of proteomic data, increase the risk of overfitting and unstable biomarker selection, while limiting the amount of data available for model development. Overcoming these challenges is essential for developing accurate, generalizable and scalable prognostic models that can leverage heterogeneous ALS proteomic datasets.

Here, we present <u>P</u>r<u>O</u>teomics-enhanced su<u>R</u>vival prediction via <u>T</u>abular foundation models for <u>ALS</u> (PORTALS), a machine learning framework integrating clinical features and plasma proteomics for individualized ALS survival prediction. PORTALS combines multistage protein selection with survival adaptation of TabPFN, a pretrained tabular foundation model^23^, to address the challenges of high-dimensional proteomics and limited training sample sizes. To enable cross-platform application and cohort integration, we incorporated AART^20^, our previously developed proteomic translation method, to transform SomaScan and MS profiles into Olink-equivalent protein measurements. We developed PORTALS in AMBRoSIA, our newly established ALS proteomic cohort^24^, and externally validated it in three independent cohorts– Answer ALS^19^, Tel Aviv^18^ and UK Biobank (UKB)^25^–spanning SomaScan, MS and Olink technologies, respectively. PORTALS improved survival discrimination beyond conventional prognostic models, with particularly pronounced gains among patients with similar clinical and NfL-based risk estimates. We further characterized the biological relevance of 41 PORTALS-prioritized proteins, including their cell-type expression patterns and associated pathways, and investigated the relationship between proteomic aging and ALS survival. Finally, by integrating multiple cohorts, we demonstrated a positive scaling relationship between training sample size and survival prediction performance. Together, these findings establish PORTALS as a generalizable and scalable framework for proteomics-informed ALS survival prediction, enabling more precise individualized prognosis and patient stratification in clinical trials.

## Results

### PORTALS integrates clinical data and proteomics to improve ALS survival prediction

We developed PORTALS, a survival prediction framework that integrates clinical features and plasma proteomics for individualized ALS prognosis (**Fig. 1a**). PORTALS combines multistage protein selection, cross-platform proteomic translation^20^ and adaptation of a pretrained TabPFN-3 backbone^26^ to accommodate right-censored survival outcomes (**Methods**). Specifically, PORTALS incorporates three complementary prediction heads: a Horizon head that estimates survival probabilities at predefined time points, a Rank head that learns relative survival ordering, and a Cox residual head that estimates prognostic risk from martingale residuals. Predictions from the three heads are combined with equal weights to generate the final PORTALS predictions. PORTALS was developed in the Olink-profiled AMBRoSIA cohort and externally validated in three independent cohorts: Answer ALS^9^, Tel Aviv^18^ and UK Biobank^25^, spanning SomaScan, MS and Olink platforms, respectively.

**Figure 1.**
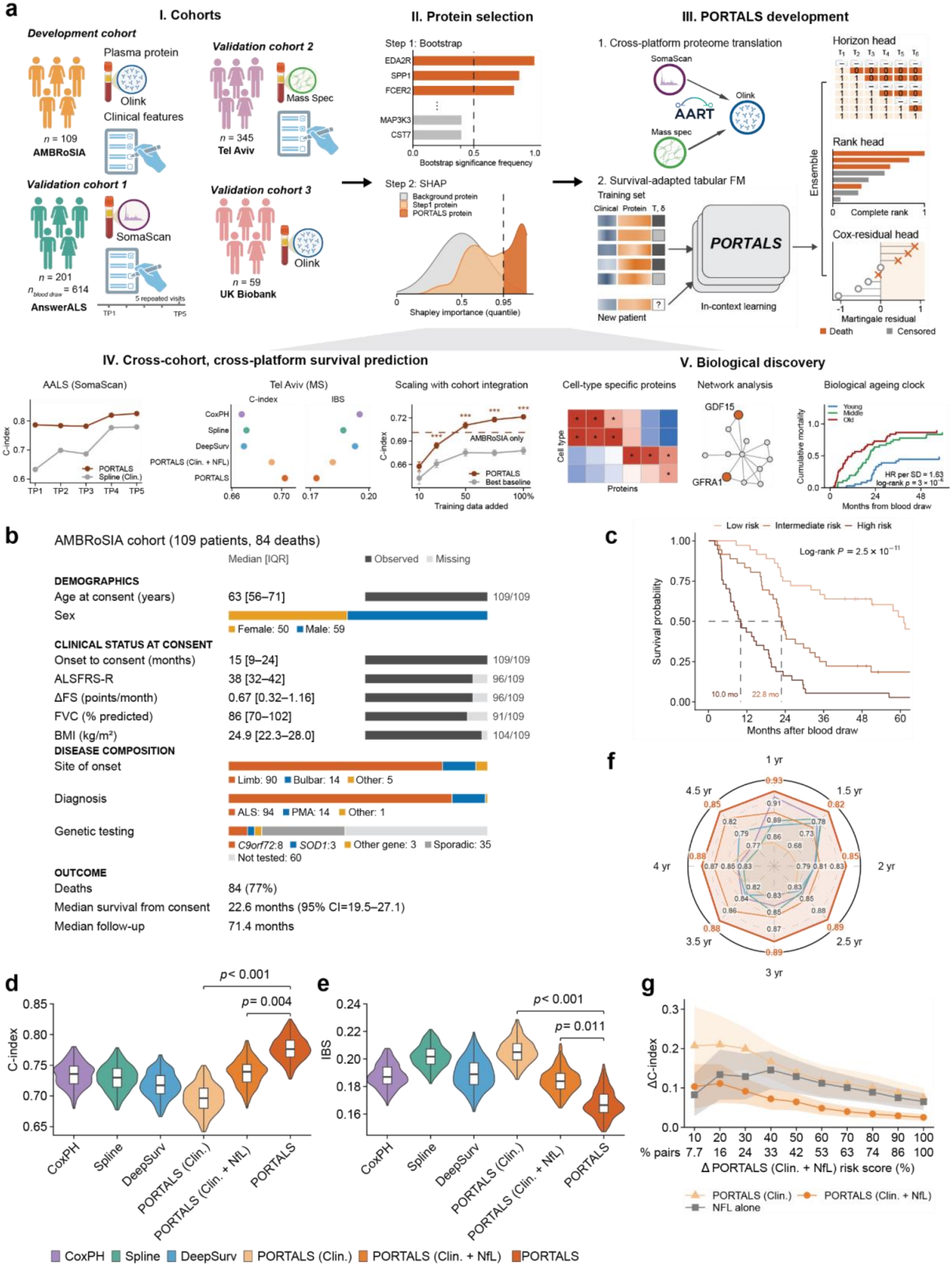
Study design and survival prediction performance in AMBRoSIA. **a**, Overview of the PORTALS framework and study design. **b**, Clinical characteristics of the AMBRoSIA development cohort (109 patients, 84 deaths). **c**, Kaplan–Meier survival curves stratified by tertiles of the mean PORTALS risk scores from held-out predictions, with survival measured from blood collection. **d,e**, Harrell’s concordance index (*C*-index; **d**, higher is better) and integrated Brier score (IBS; **e**, lower is better) across 50 repeated internal evaluations. Violin plots represent the central 99% of 500 paired test-set bootstrap replicates of the mean performance metric; white boxes indicate medians and interquartile ranges. Cox proportional hazards (CoxPH), a flexible parametric survival model (Spline) and DeepSurv were evaluated using six clinical variables and proteins selected within each training split. PORTALS (Clin.) uses clinical features alone, whereas PORTALS (Clin. + NfL) additionally includes neurofilament light chain (NfL). Brackets indicate comparisons of full PORTALS with PORTALS (Clin.) and the second-best-performing model, assessed using two-sided paired bootstrap tests. **f**, Time-dependent area under the receiver operating characteristic curve (AUROC) across eight prediction horizons spanning 12–54 months. **g**, Difference in concordance (Δ*C*-index) between full PORTALS and PORTALS (Clin.), PORTALS (Clin. + NfL) or NfL alone. Within each test split, patient pairs were ranked by the absolute difference in their clinical-plus-NfL risk scores. At each cutoff, concordance was evaluated among pairs in which one patient died and the other had at least 12 months longer observed follow-up. Points and shaded bands represent the mean ± standard error (s.e.m.) across ten splits.

The analysis-ready AMBRoSIA cohort comprised 109 patients with motor neuron disease (MND), including 94 with ALS, and 24 healthy controls (**Fig. 1b**; **Methods**). Patients with primary lateral sclerosis (PLS) were excluded, whereas those with other MND subtypes were retained to increase the sample size for downstream analyses^27,28^. During follow-up, 84 patients (77%) died. At blood collection, the median age was 63 years, median ALS Functional Rating Scale–Revised (ALSFRS-R) score was 38, and median time since symptom onset was 15 months. Consistent with previous studies^17,18^, survival was defined as the interval from blood collection to death, with a median survival of 22.6 months.

We first evaluated PORTALS in AMBRoSIA using 50 repeated train-validation-test splits, with identical splits across methods to ensure fair comparisons (**Methods**). Benchmark models included Cox proportional hazards (CoxPH), a Royston–Parmar flexible parametric survival model adapted from the ENCALS framework (Spline)^5^, and DeepSurv^29^ (**Methods**), representing established statistical and deep learning approaches to survival prediction. Based on averaged held-out predictions, PORTALS stratified patients into three risk groups with distinct survival outcomes: median survival was 10.0 months in the high-risk group and 22.8 months in the intermediate-risk group, whereas median survival was not reached in the low-risk group (**Fig. 1c**). PORTALS achieved a mean concordance index (*C*-index) of 0.776 (95% bootstrap confidence interval [CI], 0.737–0.816) and an integrated Brier score (IBS) of 0.156 (95% CI, 0.150–0.190), representing a 5.9% improvement in *C*-index (0.776 versus 0.733; *P* = 6.7 × 10⁻⁴) and a 10.9% reduction in IBS (0.156 versus 0.175; *P* = 9.8 × 10⁻⁵) relative to the best-performing baseline method, CoxPH (**Fig. 1d,e**). Statistical comparisons were performed using two-sided paired bootstrap tests with resampling at the patient level^30^ to account for dependence across repeated data splits^31^, unless otherwise specified.

To assess the contributions of different feature sets, we evaluated PORTALS using clinical features alone, proteomic features alone, or clinical features combined with NfL. Notably, the full PORTALS model significantly outperformed the clinical-plus-NfL model, improving the *C*-index by 5.6% (0.776 versus 0.735; *P* = 0.004) and reducing IBS by 8.2% (0.156 versus 0.170; *P* = 0.011; **Fig. 1d,e**). These improvements demonstrate the added prognostic value of plasma proteins beyond NfL and clinical predictors. Broader comparisons across benchmark models and feature configurations further supported the superior performance of the full PORTALS model (**Supplementary Fig. 1a,b**). PORTALS also achieved the highest mean time-dependent area under the receiver operating characteristic curve (AUROC) across prediction horizons of 12 –54 months (0.821–0.933) and the highest mean average precision (AP) at 18–54 months (0.753– 0.940), with AP comparable to CoxPH at 12 months (**Fig. 1f, Supplementary Fig. 1c–j**).

To determine whether additional plasma proteins were particularly informative when established predictors provided limited survival discrimination, we examined patient pairs with similar clinical-plus-NfL risk estimates but survival times differing by at least 12 months. Pairs were ranked by the absolute difference in their clinical-plus-NfL risk scores (**Fig. 1g**; **Methods**). Among the 10% of pairs with the most similar risk estimates, involving 83 patients, the full PORTALS model achieved a mean *C*-index of 0.684, representing a 16% improvement over the clinical-plus-NfL model (*C*-index = 0.590, Δ*C*-index = 0.094). This gain was substantially greater than the 5.6% improvement (Δ*C*-index = 0.041) observed in the overall cohort. The benefit of the full model progressively diminished as differences in clinical-plus-NfL risk estimates increased. Across all evaluated pairs, PORTALS also improved the *C*-index by 9.7% (Δ*C*-index = 0.075) and 8.4% (Δ*C*-index = 0.066) compared with clinical-only PORTALS and NfL alone, respectively. Together, these findings demonstrate that incorporating a broader plasma protein panel significantly enhances survival discrimination, particularly among patients whose prognoses are difficult to distinguish using clinical characteristics and NfL.

### Multistage feature selection defines an ALS prognostic protein panel

To improve feature selection robustness and support generalizable survival prediction with limited training samples, we implemented a multistage protein selection strategy^32^. Because proteins associated with disease status and survival may capture complementary aspects of disease biology, we incorporated both signals to identify candidate prognostic biomarkers. We first screened 5,342 Olink-measured proteins in the AMBRoSIA cohort for differential abundance between patients with MND and healthy controls, as well as linear and nonlinear associations with survival (**Fig. 2a**; **Methods**). Notably, nonlinear screening identified both U-shaped and inverted U-shaped associations with mortality risk, exemplified by EDAR and GDF15, respectively (**Supplementary Fig. 2a**). Bootstrap-based screening yielded 99 candidate proteins, which were further evaluated for their contributions to PORTALS survival predictions in held-out patients (**Methods**). Of these, 41 exhibited greater SHAP importance than expected from background proteins (empirical *P* < 0.05), forming the final PORTALS prognostic panel. This panel included established ALS-associated proteins, such as NfL, EDA2R, SPP1 and TNFRSF12A (**Fig. 2b**).

**Figure 2.**
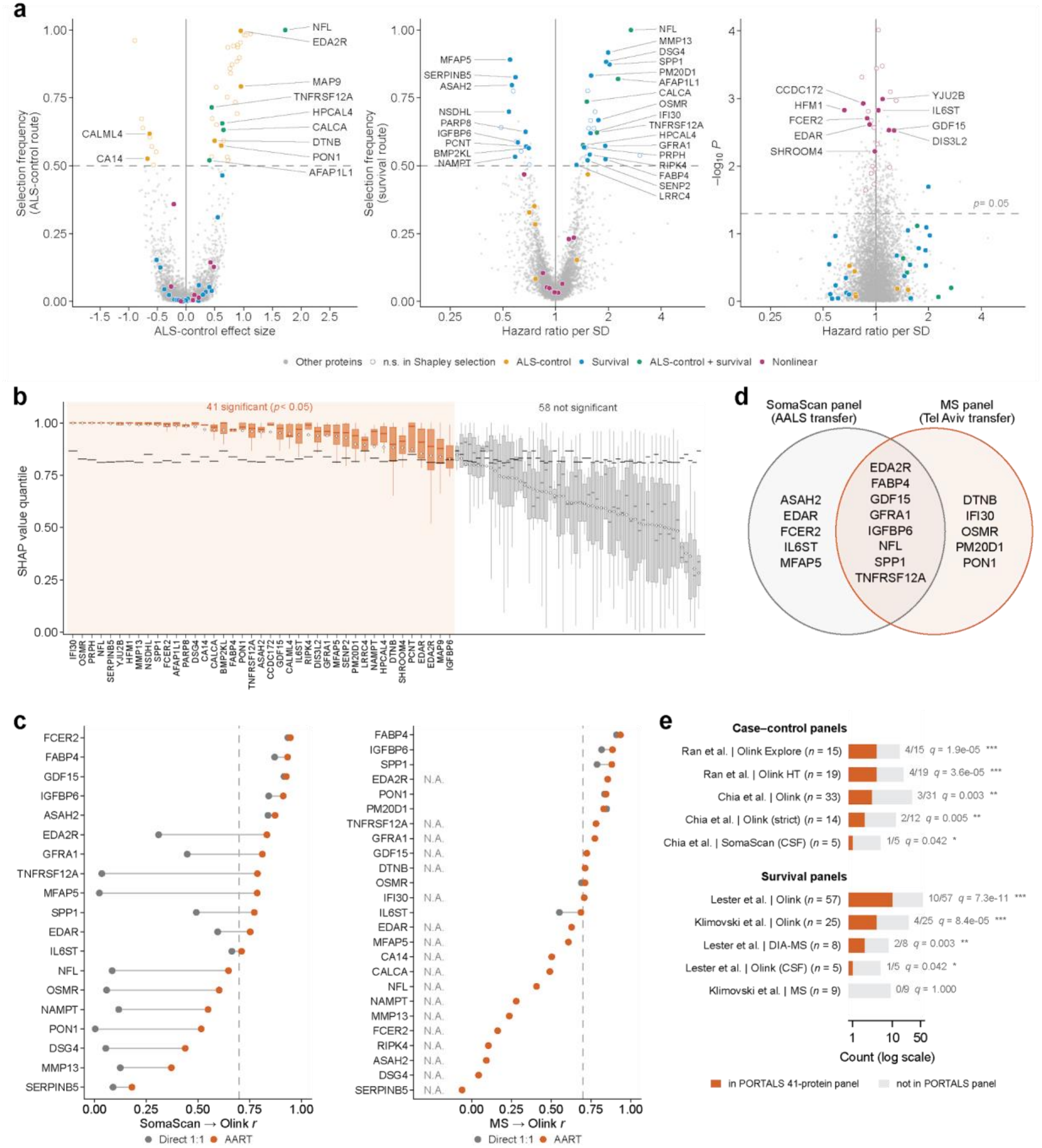
Multistage selection of prognostic proteins. **a,** Step 1: Screening of 5,342 proteins in AMBRoSIA. Bootstrap selection frequency is plotted against adjusted case–control differences (left), hazard ratios (HRs) per standard deviation (s.d.) increase in protein abundance (middle), and nonlinear survival associations versus linear HRs (right). Grey dots represent other proteins, open circles indicate candidates not retained in Step 2, and colored filled circles distinguish selection routes for proteins in the final panel. Dashed lines indicate a selection frequency of 0.5. **b,** Step 2: SHAP importance of 99 candidate proteins relative to background proteins. Boxes indicate medians and interquartile ranges across eligible splits, diamonds indicate means, and black bars represent the 95th percentile of the matched null distribution. Orange highlights the 41 proteins retained at an empirical *P* < 0.05. **c,** Cross-platform translation accuracy, measured by Pearson correlation (*r*), for SomaScan-to-Olink (left) and mass spectrometry (MS)-to-Olink (right) translation. Orange indicates AART-translated measurements, and grey indicates direct same-target mapping. Dashed lines mark the reliability threshold (*r* = 0.7). N.A. indicates that a protein was not directly measured by MS but could be inferred using AART. **d,** Platform-specific transfer panels comprising 12 proteins meeting the translation reliability threshold (*r* ≥ 0.7), together with separately retained NfL. **e,** Overlap between the 41-protein PORTALS panel and ten previously reported ALS-associated proteomic signatures. Enrichment was assessed using one-sided hypergeometric tests with Benjamini–Hochberg correction across the ten signatures (* *q* < 0.05, ** *q* < 0.01, *** *q* < 0.001).

To enable cross-platform application of PORTALS, we employed AART^20^, our previously developed proteomic translation method, to harmonize measurements from other platforms to the Olink scale. AART translation models were developed using external datasets independent of the ALS cohorts. For external validation, we retained only proteins meeting a predefined translation reliability threshold (Pearson’s *r* ≥ 0.7; **Fig. 2c,d**; **Methods**). We evaluated translation accuracy in held-out reference samples with paired proteomic measurements, using directly measured Olink values as the reference. These samples were drawn from the China Kadoorie Biobank (CKB)^33^ for SomaScan-to-Olink translation and PEX-LC^34^ for MS-to-Olink translation. Among 19 proteins evaluated for SomaScan-to-Olink translation, AART increased the median Pearson correlation with measured Olink values from 0.31 using direct mapping to 0.77, with 12 non-NfL proteins meeting the translation threshold (**Fig. 2c**). Longitudinal analyses in Answer ALS further revealed protein-dependent differences in the preservation of within-patient trajectories following translation, with greater consistency observed for some proteins, including GDF15, than for others, including NfL (**Supplementary Fig. 2b**). For MS-to-Olink translation, only seven of the 25 evaluated proteins were directly detected by MS. AART enabled estimation of all 25 proteins (median *r* = 0.69) and increased the median correlation among the seven directly measured proteins from 0.82 with direct mapping to 0.85, yielding 12 proteins that met the reliability threshold (**Fig. 2c**). Accordingly, PORTALS models for Answer ALS and Tel Aviv each incorporated 12 reliably translated non-NfL proteins alongside NfL, which was independently measured in serum in Answer ALS and inferred from MS profiles using AART in Tel Aviv.

To assess the disease relevance of the selected proteins, we compared the PORTALS panel with previously reported ALS-associated proteomic signatures. The panel showed significant enrichment for nine of ten previously reported ALS case-control^12,13^ and survival-associated protein biomarkers^17,18^ (**Fig. 2e**). The largest overlap was observed with the Olink-based survival biomarkers reported by Lester et al.^17^, with 10 of its 57 proteins shared with PORTALS (Benjamini–Hochberg-adjusted *q* = 7.3×10^-11^). The only exception was the nine-protein MS-based survival signature reported by Klimovski et al.^18^, which showed no overlap with PORTALS.

### PORTALS improves survival prediction in the longitudinal Answer ALS cohort

We first externally validated PORTALS in the longitudinal Answer ALS cohort, comprising 201 patients with ALS, of whom 105 died during follow-up. The cohort included 614 blood samples collected across up to five visits per patient and profiled using the SomaScan 7K Assay v4.1 (SomaLogic)^19^. Serum NfL was independently quantified using the Siemens Atellica immunoassay. For external validation, PORTALS and benchmark models were trained on AMBRoSIA data using clinical features, 12 non-NfL proteins reliably translatable from SomaScan to Olink, and NfL (**Methods**). Given the limited concordance between SomaScan- and immunoassay-measured NfL^35^ (*r* = 0.04, **Supplementary Fig. 3a,b**), we used immunoassay-measured serum NfL in Answer ALS.

Across all visits, PORTALS achieved a mean visit-specific *C*-index of 0.799 (95% CI, 0.762–0.837), representing a 5.4% improvement over the best-performing baseline, CoxPH (*C*-index = 0.758; *P* = 0.003; **Fig. 3a**). PORTALS also obtained a mean IBS of 0.161 (95% CI, 0.140– 0.185), a 10.6% reduction relative to the best-performing baseline, DeepSurv (IBS = 0.180; *P* = 0.012; **Fig. 3b**). Notably, PORTALS retained a strong predictive performance without NfL (C-index = 0.770, IBS = 0.172), outperforming the best-performing baselines on both metrics (**Fig. 3a,b**). This result reinforces the prognostic contributions of non-NfL proteins. Across an expanded set of benchmark models and feature configurations, the full PORTALS model achieved the highest overall mean *C*-index and lowest mean IBS, consistently ranking among the top two models by *C*-index at every visit (**Supplementary Fig. 4**).

**Figure 3.**
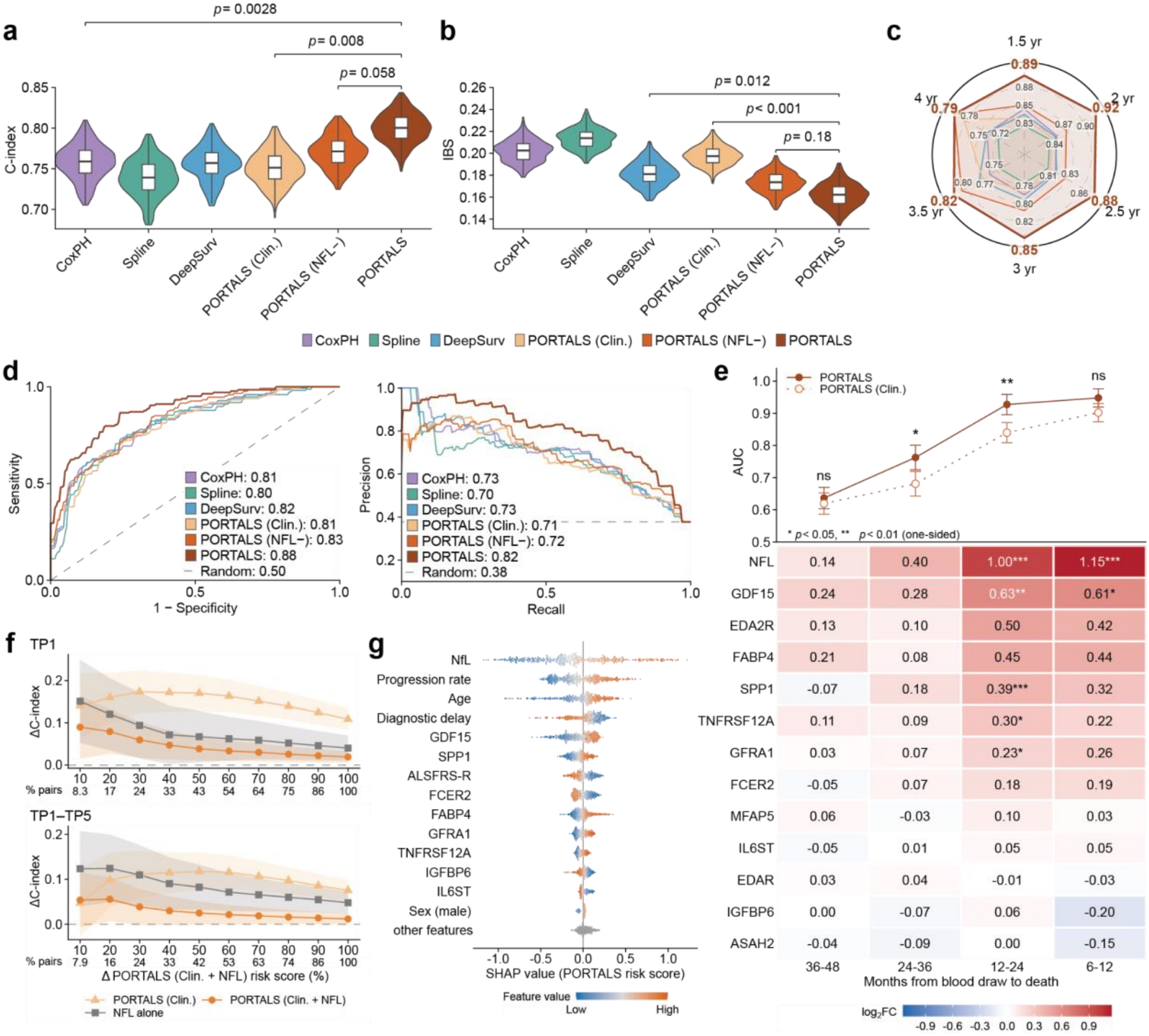
PORTALS improves survival prediction across longitudinal assessments in Answer ALS. **a,b,** Harrell’s concordance index (*C*-index; **a**, higher is better) and integrated Brier score (IBS; **b**, lower is better) over 6–48 months, averaged across five visits in 201 patients with 614 blood draws and 105 deaths. Full PORTALS incorporated six clinical variables, 12 AART-translated SomaScan proteins and independently measured serum neurofilament light chain (NfL). PORTALS (Clin.) used clinical features alone, whereas PORTALS (NfL−) included clinical features and the 12 non-NfL proteins. Violin plots show the central 99% of 500 paired patient-level bootstrap estimates, with all blood draws from each resampled patient retained together. White boxes indicate medians and interquartile ranges. Brackets indicate comparisons between models using two-sided paired bootstrap tests. **c,** Mean visit-specific area under the receiver operating characteristic curve (AUROC) across six prediction horizons from 18 to 48 months. **d,** Visit-averaged receiver operating characteristic (ROC) curves (left) and precision–recall curves (right) for death within 30 months of blood collection. Legends report mean visit-specific AUROC and average precision (AP). **e,** AUROC of full and clinical-only PORTALS stratified by time from blood collection to death (top), and corresponding differences in mean log_2_-transformed protein abundance relative to long-term survivors (bottom). Samples collected 36–48, 24–36, 12–24 and 6–12 months before death (*n* = 60, 72, 72 and 33, respectively) were compared with 78 samples from 31 patients who survived at least 48 months after collection. AUROC error bars indicate 95% confidence intervals from 2,000 patient-level bootstrap resamples (* *P* < 0.05, ** *P* < 0.01; one-sided paired bootstrap tests). Heatmap asterisks indicate Benjamini–Hochberg-adjusted *P* values across 13 proteins within each interval (* *q* < 0.05, ** *q* < 0.01, *** *q* < 0.001). **f,** Difference in concordance (Δ*C*-index) between full PORTALS and PORTALS (Clin.), PORTALS (Clin. + NfL) or serum NfL alone. Patient pairs were ranked by the absolute difference in clinical-plus-NfL risk scores at the first visit (top) or within each visit before pooling across visits (bottom). At each cutoff, concordance was evaluated among pairs in which one patient died and the other had at least 12 months longer observed follow-up. Shaded bands indicate ±1 patient-level bootstrap standard error. **g,** SHAP contributions of individual features to predicted risk across blood draws. Positive SHAP values indicate higher predicted risk, and color denotes feature-value percentile.

Across prediction horizons of 18–48 months, PORTALS achieved visit-specific AUROCs of 0.79–0.92 and AP values of 0.62–0.89, outperforming conventional benchmark models across the evaluated horizons (**Fig. 3c**, **Supplementary Fig. 5a–e**). At 48 months, the NfL-excluded PORTALS model obtained a comparable AUROC. At the 30-month horizon, PORTALS achieved an AUROC of 0.88 and AP of 0.82, compared with 0.82 and 0.73, respectively, for the best-performing baseline models (**Fig. 3d**).

Leveraging the longitudinal design of Answer ALS, we next examined how PORTALS’ discriminative performance varied with the interval between blood collection and death. Samples collected at predefined intervals before death were compared with those from patients surviving at least 48 months after sampling. PORTALS demonstrated progressively stronger discrimination as the interval to death shortened, with AUROC increasing from 0.64 at 36–48 months before death to 0.95 at 6–12 months (**Fig. 3e**). Notably, PORTALS significantly outperformed the clinical-only model at 24–36 months (AUROC = 0.76 versus 0.68; one-sided paired bootstrap *P* < 0.05) and 12–24 months before death (AUROC = 0.93 versus 0.84; one-sided paired bootstrap *P* < 0.01). These improvements highlight the added prognostic value of plasma proteomics for distinguishing survival outcomes up to three years before death. Consistent with these findings, NfL, GDF15, SPP1, TNFRSF12A and GFRA1 showed elevated circulating levels in samples collected 12–24 months before death compared with the long-surviving reference group. All five proteins were also elevated at 6–12 months, although only NfL and GDF15 reached statistical significance. Together, these findings highlight the value of integrating plasma proteomics with clinical features to improve survival discrimination well before death, supporting more informative prognostic assessment and patient stratification.

We further investigated whether PORTALS improved survival discrimination among patients with similar clinical-plus-NfL risk estimates, using the same pairwise comparison strategy as in AMBRoSIA (**Methods**). At the first visit, among the 10% of patient pairs with the most similar clinical-plus-NfL risk scores, PORTALS achieved a *C*-index of 0.650, representing a 16.1% improvement over the clinical-plus-NfL model (C-index = 0.560, Δ*C*-index = 0.09; **Fig. 3f**). The improvement increased to 30.2% relative to serum NfL alone (C-index = 0.499, Δ*C*-index = 0.151). The benefit of incorporating additional proteins progressively diminished as differences in clinical-plus-NfL risk estimates increased (**Fig. 3f**). Pooling within-visit patient pairs across all five visits yielded improvements of 9.9% (Δ*C*-index = 0.054), 8.6% (Δ*C*-index = 0.047), and 26.2% (Δ*C*-index = 0.124) over the clinical-plus-NfL model, clinical-only model, and serum NfL alone, respectively, among the 10% of pairs with the most similar clinical-plus-NfL risk estimates. These results further demonstrate that non-NfL plasma proteins provide complementary prognostic information, particularly among patients whose survival outcomes are difficult to distinguish using established clinical predictors and NfL.

Finally, we examined the relative contributions of clinical and proteomic features to PORTALS predictions using SHAP analysis. Serum NfL emerged as the most influential individual predictor, with GDF15 and SPP1 among the highest-ranked additional proteins (**Fig. 3g**). Clinical features, non-NfL proteins, and NfL accounted for approximately 39%, 37%, and 24% of total mean absolute SHAP attribution, respectively, indicating that non-NfL proteins collectively contributed substantially to survival predictions.

### PORTALS generalizes across independent cohorts and proteomic platforms

We further evaluated PORTALS in the Tel Aviv ALS cohort and UK Biobank to assess its generalizability across proteomic platforms and varying clinical data availability. The Tel Aviv cohort comprised 345 patients with ALS, of whom 286 died during follow-up, with 2,866 serum proteins profiled by mass spectrometry^18^ (**Methods**). For external validation, PORTALS and benchmark models were trained on AMBRoSIA data using clinical features, 12 non-NfL proteins reliably translatable from MS to Olink, and NfL. Given its established prognostic importance in ALS, NfL was included using an AART-inferred abundance estimate despite not being directly detected by MS and having moderate translation accuracy (Pearson’s *r* = 0.41; **Fig. 2c**).

In Tel Aviv, PORTALS achieved a *C*-index of 0.703 (95% CI, 0.674–0.736) and an IBS of 0.173 (95% CI, 0.160–0.185), representing a 4.6% improvement in C-index and a 7.5% reduction in IBS compared with the best-performing full-feature baseline, Spline (C-index = 0.672, IBS = 0.187; **Fig. 4a,b**). Across all benchmark models and feature configurations, the full PORTALS model yielded the best overall performance (**Supplementary Fig. 6a,b**), followed by clinical-plus-NfL PORTALS in *C*-index (C-index = 0.692) and NfL-excluded PORTALS in IBS (IBS = 0.177). Among conventional models, clinical-plus-NfL CoxPH performed best (*C*-index = 0.685, IBS = 0.181; **Supplementary Fig. 6a,b**). PORTALS also obtained the highest time-dependent AUROC across prediction horizons of 6–54 months (0.75–0.81) and the highest AUPRC at 12–54 months (0.63–0.94), with AUPRC comparable to the Spline model at 6 months (**Fig. 4c**, **Supplementary Fig. 6c–j**). At the 36-month horizon, PORTALS achieved an AUROC of 0.776 and an AUPRC of 0.867, compared with 0.731 and 0.843, respectively, for the best-performing baseline model, DeepSurv (**Fig. 4d**).

**Figure 4.**
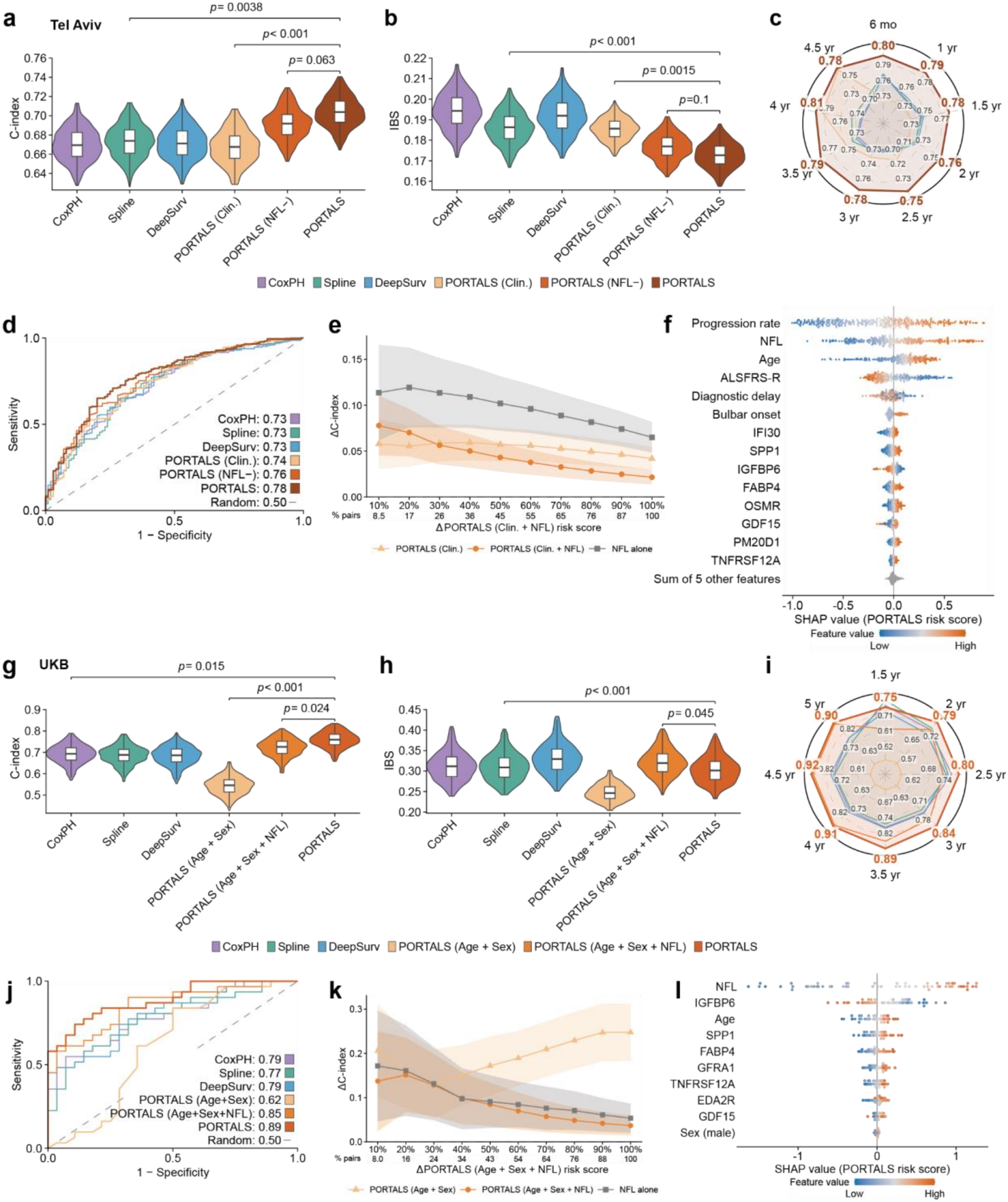
PORTALS generalizes across the Tel Aviv and UK Biobank cohorts. **a,b,** Harrell’s concordance index (*C*-index; **a**, higher is better) and integrated Brier score (IBS; **b**, lower is better) over 6–48 months in the Tel Aviv cohort (345 patients, 286 deaths). Full PORTALS incorporated clinical features, 12 AART-translated mass spectrometry (MS) proteins and an NfL abundance estimate inferred from MS profiles. **c,d,** Time-dependent area under the receiver operating characteristic curve (AUROC) across nine prediction horizons from 6 to 54 months (**c**) and receiver operating characteristic (ROC) curves for death within 36 months (**d**). **e,** Difference in concordance (Δ*C*-index) between full PORTALS and models using clinical features alone, clinical features plus inferred NfL, or inferred NfL alone. **f,** SHAP contributions of individual features to predicted risk in Tel Aviv. **g,h,** *C*-index (**g**, higher is better) and IBS over 6–48 months (**h**, lower is better) in UK Biobank (59 patients, 45 deaths). Blood samples were collected before ALS diagnosis in 36 patients and after diagnosis in 23. Full PORTALS incorporated age, sex and Olink-measured plasma proteins. **i,j,** Time-dependent AUROC across prediction horizons from 18 to 60 months (**i**) and ROC curves for death within 42 months (**j**). **k,** Difference in concordance (Δ*C*-index) between full PORTALS and models using age and sex alone, age and sex plus NfL, or NfL alone. **l,** SHAP contributions of individual features to predicted risk in UK Biobank.

Among the 10% of Tel Aviv patient pairs with the most similar clinical-plus-NfL risk scores, PORTALS achieved a *C*-index of 0.610, representing improvements of 14.7%, 10.5%, and 23.0% over the clinical-plus-NfL model (*C*-index = 0.532, Δ*C*-index = 0.078), clinical-only model (*C*-index = 0.552, Δ*C*-index = 0.058), and NfL alone (*C*-index = 0.496, Δ*C*-index = 0.114; **Fig. 4e**), respectively. SHAP analysis identified disease progression rate, NfL, age, and ALSFRS-R score as the most important predictors (**Fig. 4f**). Clinical features, the inferred NfL proxy and other circulating proteins accounted for approximately 61%, 20% and 19% of the total mean absolute SHAP attribution, respectively.

Of 309 UK Biobank participants with ALS and Olink proteomic measurements, we restricted external validation to 59 whose first recorded ALS diagnosis occurred within two years of blood collection, of whom 45 died during follow-up (**Methods**). Because ALS-specific clinical characteristics were unavailable, we used age and sex as clinical predictors^25^. PORTALS and benchmark models were trained on AMBRoSIA using age, sex, and eight proteins shared between the UKB Olink dataset and the PORTALS protein panel. PORTALS achieved a *C*-index of 0.758 (95% CI, 0.676–0.825), representing a 9.6% improvement over CoxPH (*C*-index = 0.691; *P* = 0.015; **Fig. 4g**, **Supplementary Fig. 7a**). However, PORTALS obtained an IBS of 0.302, comparable to the spline-based model (IBS = 0.308) but higher than those of models using age and sex alone (IBS = 0.244–0.247; **Fig. 4h, Supplementary Fig. 7b**). PORTALS also tended to underestimate survival in UK Biobank (**Supplementary Fig. 7c**), potentially reflecting differences in sampling relative to ALS diagnosis, as AMBRoSIA samples were collected around diagnosis, whereas most UK Biobank samples were obtained before diagnosis.

Despite differences in clinical data availability and sampling time, PORTALS achieved the highest time-dependent AUROC across prediction horizons of 24–60 months (0.79–0.92; **Fig. 4i**, **Supplementary Fig. 7d–j**). At the 42-month horizon, PORTALS obtained an AUROC of 0.887 and an AUPRC of 0.916, outperforming the best-performing baseline model, DeepSurv, by 11.7% and 8.8%, respectively (AUROC = 0.794, AUPRC = 0.842; **Fig. 4j**). Among the 10% of UK Biobank patient pairs with the most similar age-, sex-, and NfL-based risk estimates, PORTALS obtained a *C*-index of 0.725, compared with 0.588 for the age-sex-NfL model, 0.520 for the age-sex model, and 0.554 for NfL alone, corresponding to improvements of 23.3% (Δ*C*-index = 0.137), 39.4% (Δ*C*-index = 0.205), and 30.9% (Δ*C*-index = 0.171), respectively (**Fig. 4k**). Unlike the patterns observed in the other cohorts, the advantage of PORTALS over the age-sex model increased as progressively more patient pairs were included beyond the 30% threshold. This pattern may partly reflect differences in age at blood draw between the two cohorts (two-sample Kolmogorov–Smirnov test, *P* = 1.5 × 10⁻⁴, **Supplementary Fig. 8**). SHAP analysis identified NfL, IGFBP6, and age as the leading predictors (**Fig. 4l**). Demographic features (age and sex), NfL and other circulating proteins accounted for 9.1%, 46.8%, and 44.2% of the total mean absolute SHAP attribution, respectively.

Together, these findings support the generalizability of PORTALS across independent ALS cohorts with distinct proteomic technologies, patient populations and clinical data availability, demonstrating improved survival discrimination beyond established prognostic models and biomarkers.

### PORTALS proteins implicate ALS-relevant cell types and biological pathways

To investigate the biological relevance of the 41-protein PORTALS panel, we integrated cell-type expression profiles, disease-associated proteomic signatures, and protein interaction networks. Of the 41 proteins, 40 mapped to genes represented in the Human Protein Atlas single-cell transcriptomic reference (v25.1)^36^. Their expression patterns across 154 cell types revealed nine distinct clusters (**Fig. 5a**; **Methods**). Cluster C4 included NfL, GFRA1 and HPCAL4, which exhibited preferential expression in neural cell types, whereas cluster C5 included EDA2R, which showed elevated expression in skeletal muscle myonuclei (**Fig. 5b**). These patterns align with cellular processes implicated in ALS pathogenesis. Previous single-nucleus studies of the human motor cortex have identified selectively vulnerable populations of layer 5 neurons^37,38^, while studies in *SOD1* ALS mice have revealed extensive transcriptional remodeling of skeletal muscle myonuclei in response to denervation^39^.

**Figure 5.**
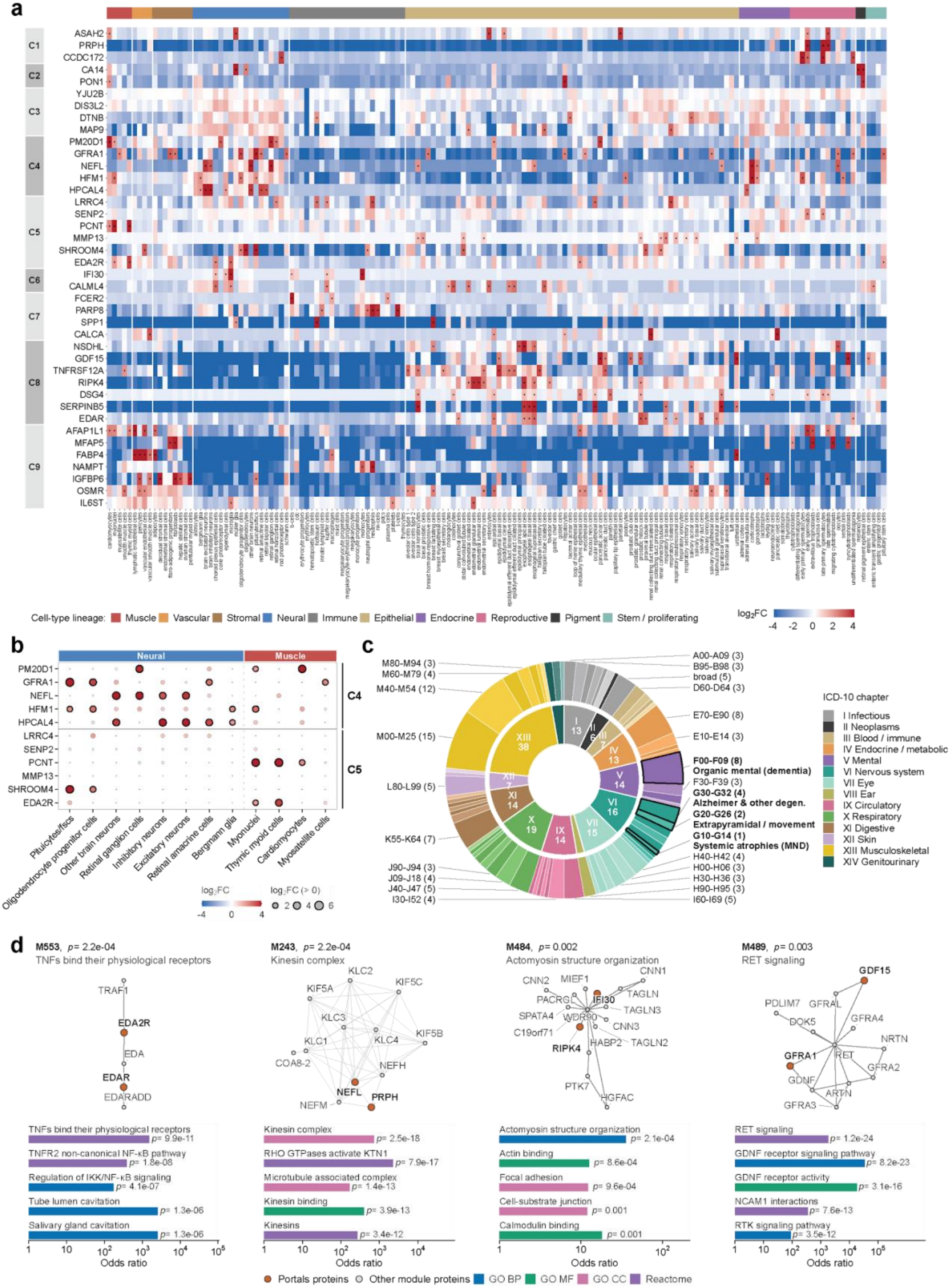
PORTALS prognostic proteins implicate ALS-relevant cell types and biological pathways. **a,** Expression profiles of genes encoding 40 PORTALS proteins across 154 cell types from the Human Protein Atlas (v25.1). Rows represent nine gene clusters, and columns are grouped into ten cell lineages. Colors indicate log_2_ expression relative to the mean across the other 153 cell types. Black dots denote enhanced expression (nCPM ≥ 1 and at least fourfold higher than the mean across other cell types). **b,** Expression patterns of genes in clusters C4 and C5 across selected neural and skeletal muscle cell types. **c,** Distribution of diseases with plasma proteomic signatures significantly enriched for PORTALS proteins. Of 660 disease signatures evaluated, 191 showed significant enrichment, of which 184 mapped to the displayed ICD-10 chapters (inner ring) and blocks (outer ring). Segment widths represent disease counts. Outlined segments highlight blocks encompassing motor neuron disease, dementia and related disorders, other degenerative diseases of the nervous system, and movement disorders. Enrichment was assessed using one-sided hypergeometric tests with Benjamini–Hochberg correction across 660 signatures (*q* < 0.05). **d,** Four STRING protein association modules enriched for PORTALS proteins (one-sided hypergeometric *P* < 0.05). Orange nodes indicate PORTALS proteins in modules M553 (EDA2R and EDAR), M243 (NfL and peripherin), M484 (IFI30 and RIPK4) and M489 (GDF15 and GFRA1); grey nodes represent other module proteins. Edges indicate high-confidence STRING associations. Module headings report *P* values for PORTALS protein enrichment. Bar plots show odds ratios for the five highest-ranked Gene Ontology or Reactome terms within each module, with nominal *P* values indicated alongside each bar.

We next examined the broader disease relevance of the PORTALS panel by comparing it with published plasma proteomic signatures associated with 660 incident diseases^10^. The panel was significantly enriched for signatures associated with 191 diseases after multiple-testing correction (Benjamini–Hochberg-adjusted *q* < 0.05; **Fig. 5c**; **Methods**). Notably, the motor neuron disease (MND) signature shared three of its 29 proteins with PORTALS—EDA2R, GDF15 and NfL—representing an 11.7-fold enrichment (*q* = 0.0074). These three proteins were also shared across all 15 enriched signatures within the highlighted ICD-10 disease categories (**Fig. 5c**), encompassing MND, dementia and other organic mental disorders, degenerative diseases of the nervous system, and movement disorders. These findings suggest that PORTALS captures circulating protein signals associated with a broader spectrum of neurological disorders.

To characterize the biological pathways represented by the PORTALS panel, we mapped its proteins onto the STRING v12 protein-protein interaction network and identified four modules significantly enriched for panel proteins (*P* < 0.05, one-sided hypergeometric test; **Fig. 5d**; **Methods**). These modules implicated processes related to neuronal structure, intracellular transport, cytoskeletal organization and receptor signaling. Module M243 (FDR = 7.7 × 10 ^-4^), containing NfL and peripherin (PRPH), was enriched for the kinesin complex (adjusted *P* = 3.5 × 10^-15^) and included KIF5A, an axonal transport motor encoded by an ALS-associated gene^40^. Module M553 (FDR = 7.7 × 10^-4^), containing EDA2R and EDAR, was enriched for TNF-family ligand–receptor interactions (adjusted *P* = 2.1 × 10^-7^), highlighting inflammatory signaling pathways implicated in ALS progression^41,42^. Module M484 (FDR = 0.0047), containing IFI30 and RIPK4, was associated with actomyosin organization (*P* = 2.1 × 10^-4^), consistent with the involvement of cytoskeletal dysfunction in ALS pathogenesis^43,44^. Finally, module M489 (FDR = 0.0056), containing GDF15 and GFRA1, was enriched for RET signaling (adjusted *P* = 2.5 × 10^-21^). GFRA1 is a coreceptor in GDNF–RET signaling, and muscle-directed GDNF expression has been shown to preserve neuromuscular function and delay disease progression in *SOD1* ALS mice^45^. Supporting their prognostic relevance, GDF15 and GFRA1 were elevated in Answer ALS samples collected 12–24 months before death compared with samples from patients surviving at least 48 months (**Fig. 3e**), while GDF15 ranked among the leading non-NfL contributors to PORTALS predictions (**Fig. 3g**).

Together, these analyses link the PORTALS prognostic protein panel to ALS-relevant cell types and biological pathways, supporting its biological relevance to ALS survival prediction.

### PORTALS-derived proteomic aging clock is associated with ALS survival

We next investigated whether the PORTALS protein panel captures age-related molecular variation and whether this variation is associated with ALS survival. Of the 41 PORTALS proteins, 19, including NfL, were available across all four cohorts. Using these proteins, we developed a proteomic aging clock by training a ridge regression model to predict chronological age in 41,185 UK Biobank participants (**Methods**). In fivefold cross-validation, protein-predicted age correlated with chronological age (Pearson’s *r* = 0.679; mean absolute error = 4.85 years; **Fig. 6a**), with EDA2R, NfL and GDF15 exhibiting the largest positive regression coefficients (**Fig. 6b**). When applied to the ALS cohorts, protein-predicted age remained correlated with chronological age in AMBRoSIA (*r* = 0.478), Answer ALS at the first visit (*r* = 0.717) and Tel Aviv (*r* = 0.598), with mean absolute errors ranging from 6.52 to 10.85 years (**Fig. 6c–e**).

**Figure 6.**
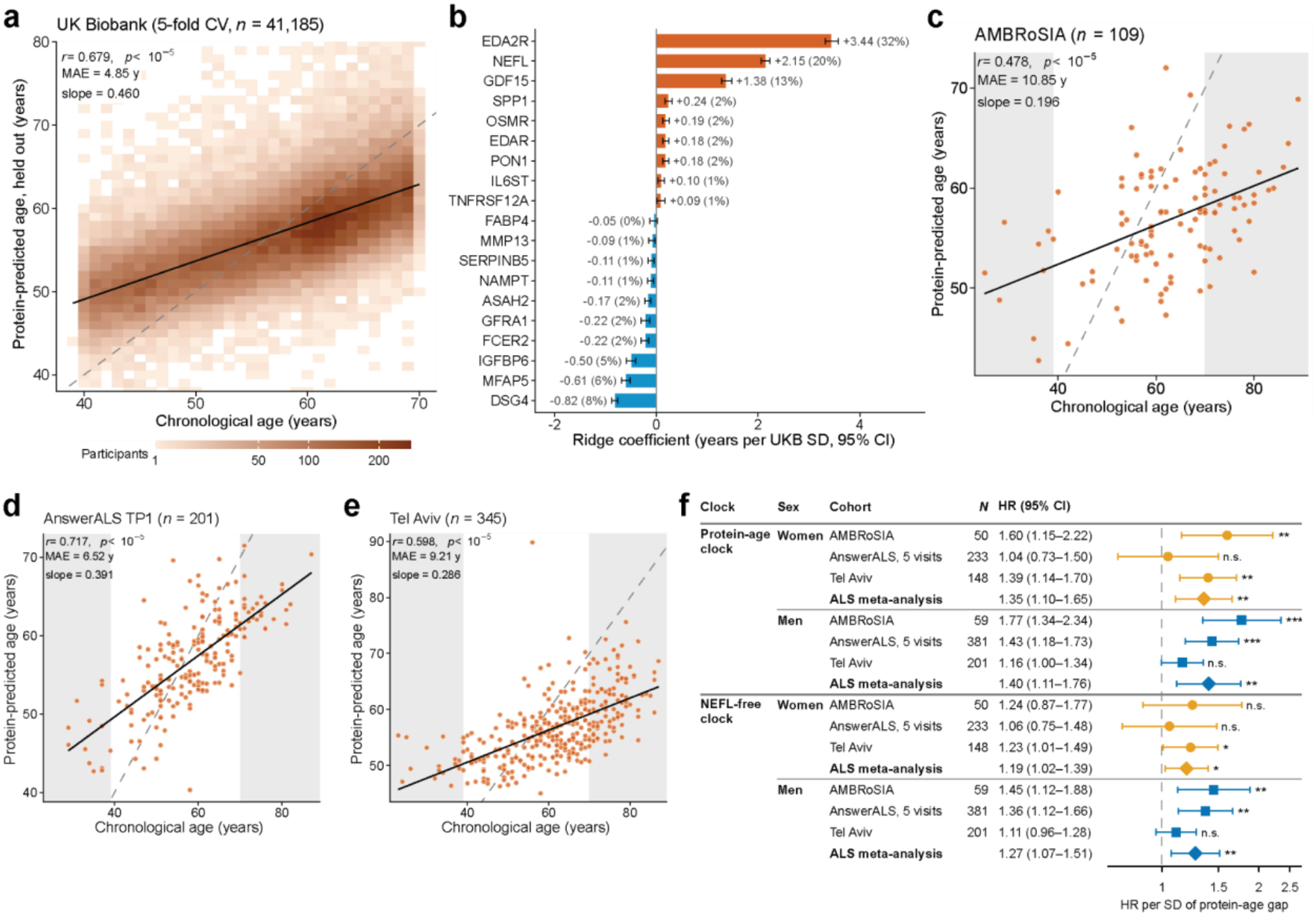
Association between proteomic aging and ALS survival. **a,** Chronological age versus age predicted by the 19-protein aging clock in 41,185 UK Biobank participants using fivefold cross-validation. Tile colors indicate participant counts. The solid line represents the fitted regression line, and the dashed line indicates the line of identity. Pearson correlation (*r*) and mean absolute error (MAE, years) are shown. **b,** Ridge regression coefficients expressed as years per standard deviation (SD) increase in protein abundance. Error bars indicate 95% confidence intervals from 1,000 bootstrap refits. Percentages represent each protein’s contribution to the sum of absolute regression coefficients. **c–e,** Protein-predicted age versus chronological age in AMBRoSIA (**c**, 109 patients), Answer ALS at the first visit (**d**, 201 patients) and Tel Aviv (**e**, 345 patients), using the aging clock trained in UK Biobank. Each point represents one patient. Grey shading indicates ages outside the UK Biobank training range (39–70 years). **f,** Hazard ratios (HRs) for death per SD increase in proteomic age gap, calculated using the full aging clock or a clock refitted without neurofilament light chain (NfL). Proteomic age gap was defined as predicted minus chronological age, adjusted for chronological age and standardized within each cohort, separately by visit in Answer ALS. Circles and squares represent age-adjusted HRs for women and men, respectively, with whiskers indicating 95% confidence intervals. Diamonds represent pooled estimates from random-effects meta-analyses. The Answer ALS analysis included 614 blood draws from 201 patients, accounting for repeated measurements within individuals. Asterisks indicate nominal two-sided Wald test significance (* *P* < 0.05, ** *P* < 0.01, *** *P* < 0.001).

We next assessed whether the proteomic age gap, defined as protein-predicted age minus chronological age, was associated with ALS survival independently of chronological age. A greater proteomic age gap was associated with an increased hazard of death in both women and men across the three ALS cohorts after adjustment for chronological age in CoxPH models, except among women in Answer ALS and men in Tel Aviv (**Fig. 6f**; **Methods**). Sex-stratified meta-analyses showed that each standard deviation increase in the proteomic age gap was associated with a 35% higher hazard of death in women (hazard ratio [HR] = 1.35; 95% CI, 1.10 –1.65) and a 40% higher hazard in men (HR = 1.40; 95% CI, 1.11–1.76). These associations were attenuated but remained significant after excluding NfL from the aging clock, with pooled HRs of 1.19 (95% CI, 1.02–1.39) in women and 1.27 (95% CI, 1.07–1.51) in men. Together, these findings link the PORTALS-derived proteomic aging clock to ALS survival beyond chronological age, implicating accelerated biological aging in poorer ALS prognosis.

### PORTALS survival prediction improves with increasing cohort size

Finally, we investigated whether integrating multiple ALS cohorts could improve survival prediction by expanding the training sample size (**Fig. 7**; **Methods**). Using the AMBRoSIA-only model as a reference, we performed 20 repeated patient-level data splits, reserving approximately half of the patients in Answer ALS and Tel Aviv for testing and combining the remaining patients with AMBRoSIA and UK Biobank to construct a pooled development dataset of 690 patients. PORTALS was then trained on progressively larger subsets of this dataset, ranging from 10% to 100%, and evaluated on the same held-out patients within each split. Overall performance was calculated as the unweighted mean of the cohort-specific metrics for Answer ALS and Tel Aviv.

**Figure 7.**
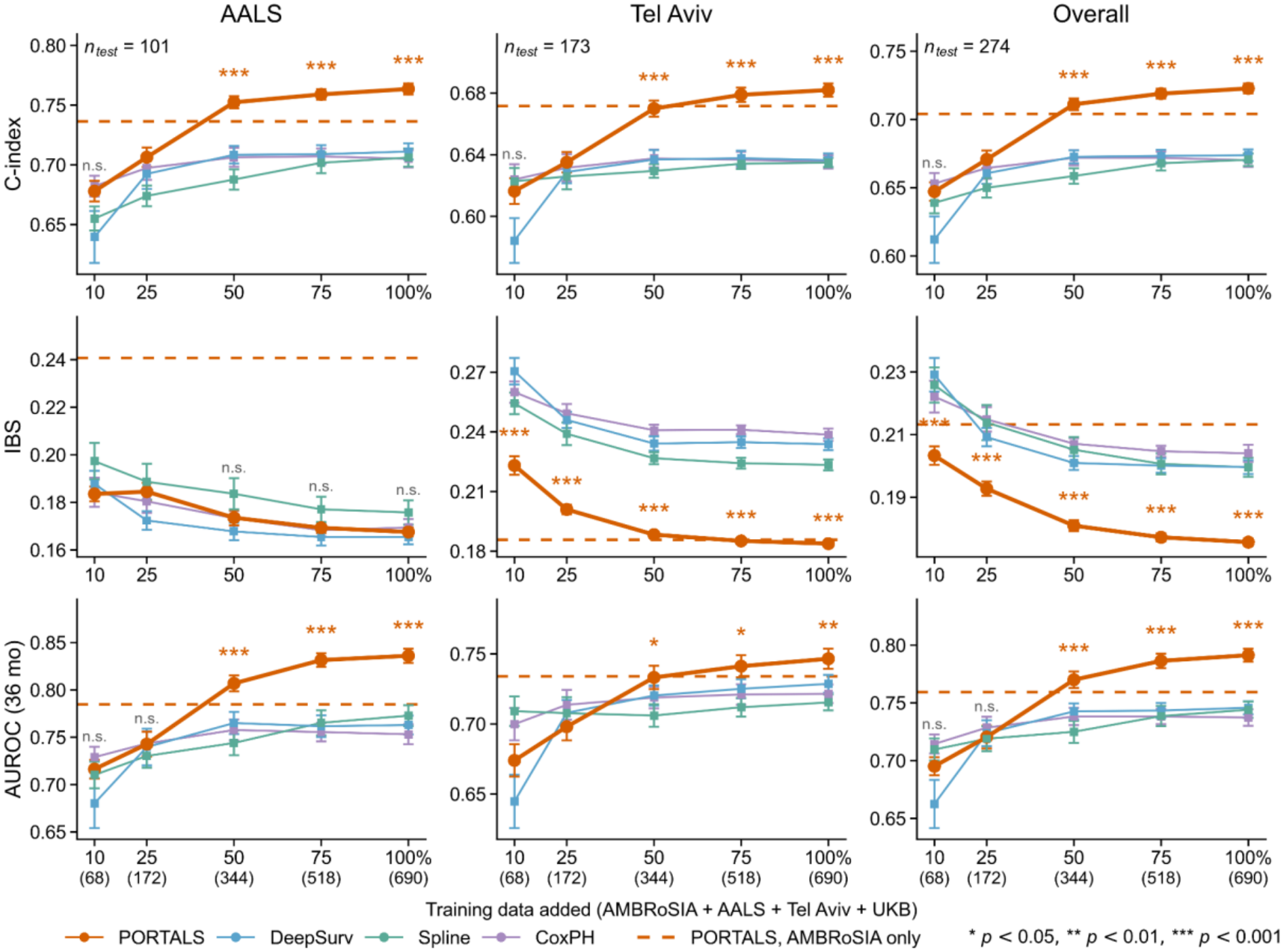
Survival prediction performance improves with increasing cohort size. PORTALS, Cox proportional hazards (CoxPH), spline-based Cox regression and DeepSurv were trained on progressively larger subsets of a pooled development dataset comprising AMBRoSIA, Answer ALS, Tel Aviv and UK Biobank. Across 20 repeated patient-level splits, training subsets included 10%, 25%, 50%, 75% and 100% of each cohort’s contribution (68, 172, 344, 518 and 690 patients, respectively). Held-out test patients remained identical across training sizes within each split. Columns show performance in Answer ALS (101 patients, first available blood draw), Tel Aviv (173 patients) and the unweighted mean of the two cohort-specific estimates, giving equal weight to both cohorts. Rows show Harrell’s concordance index (*C*-index; top, higher is better), integrated Brier score (IBS) over 6–48 months (middle, lower is better) and area under the receiver operating characteristic curve (AUROC) at 36 months (bottom, higher is better). Points and error bars represent the mean ± standard error (SE) across 20 splits. Dashed orange lines indicate the performance of PORTALS trained exclusively on AMBRoSIA and evaluated on the same held-out patients. Asterisks indicate training sizes at which PORTALS significantly outperformed the best-performing conventional benchmark for the corresponding metric, assessed using two-sided paired t-tests across splits (* *P* < 0.05, ** *P* < 0.01, *** *P* < 0.001).

As the training sample size increased from 68 to 690 patients, the overall *C*-index of PORTALS improved from 0.647 to 0.723, with consistent gains in both Answer ALS and Tel Aviv (**Fig. 7**, top row). Notably, PORTALS surpassed the AMBRoSIA-only reference model when the pooled training sample size reached 344 patients (*C*-index = 0.711). Its performance advantage over the best-performing conventional benchmark also increased with training sample size, from a *C*-index difference of −0.006 at 68 patients (*P* = 0.4, two-sided paired *t*-test) to 0.049 at 690 patients (7.3% relative improvement; *P* < 0.001, two-sided paired *t*-test), with a significant positive trend across training sizes (slope = 0.064, *P* = 2.7 × 10^-8^). At the largest training size, PORTALS achieved *C*-indices of 0.764 in Answer ALS, 0.682 in Tel Aviv, and 0.723 overall (**Fig. 7**, top row).

Increasing training sample size also improved time-dependent discrimination and reduced prediction error, as reflected by higher 36-month AUROC and lower IBS (**Fig. 7**, middle and bottom rows). With 690 training patients, PORTALS achieved an overall AUROC of 0.791 and IBS of 0.176, representing a 6.0% improvement in AUROC and a 12.0% reduction in IBS relative to the best-performing conventional benchmarks (AUROC = 0.746, IBS = 0.200). The reduction in IBS was more pronounced in Tel Aviv (0.184 versus 0.223, *P* = 3.7 × 10^-13^), whereas PORTALS and the best-performing baseline model showed comparable IBS in Answer ALS (0.168 versus 0.165, *P* = 0.49). Together, these findings highlight the capacity of PORTALS to leverage increasingly large and heterogeneous proteomic datasets for improved survival prediction, supporting foundation model adaptation as a scalable approach to individualized ALS prognosis.

## Discussion

Accurate survival prediction in ALS is essential for individualized disease management, patient stratification and clinical trial design. Here, we developed PORTALS, a survival-adapted tabular foundation model that integrates clinical features and plasma proteomics to improve individualized ALS prognosis. Across three independent external cohorts spanning SomaScan, mass spectrometry and Olink platforms, PORTALS consistently improved survival discrimination over conventional prognostic models. Notably, the benefits were particularly pronounced among patients with substantially different survival outcomes but similar risk estimates based on clinical features and NfL. These findings highlight the complementary prognostic information captured by a broader plasma protein panel, enabling more accurate discrimination of individual survival outcomes.

Established prognostic models, such as ENCALS^5^, provide individualized survival estimates based on clinical characteristics, while circulating NfL offers additional prognostic information^15^. PORTALS advances these approaches by integrating a broader protein panel with clinical features and evaluating its prognostic value across independent cohorts and proteomic platforms. To benchmark against established clinical methods, we implemented a spline-based survival model approximating ENCALS using available clinical predictors and their published transformations. Importantly, whereas the original ENCALS model predicts survival from symptom onset to death, tracheostomy or near-continuous non-invasive ventilation, PORTALS predicts survival from blood collection to death. This distinction allows contemporaneous proteomic measurements to be integrated with clinical characteristics to estimate subsequent survival from the time of assessment. Our findings therefore establish the added prognostic value of comprehensive plasma proteomics within a clinically relevant prediction framework, particularly for patients whose survival outcomes are poorly distinguished by conventional predictors.

A major strength of PORTALS is its generalizability across heterogeneous ALS cohorts with distinct proteomic technologies and clinical data availability. Validation in Answer ALS demonstrated its performance across repeated longitudinal blood collections, whereas Tel Aviv established its applicability to MS-based proteomics and UK Biobank demonstrated survival discrimination despite limited ALS-specific clinical information. These settings reflect the heterogeneity of existing ALS research datasets, in which proteomic platforms, sampling schedules and clinical characteristics often differ substantially. PORTALS addresses these challenges through cross-platform proteomic translation and flexible integration of available clinical and molecular features, providing a framework for leveraging previously collected datasets and supporting broader application in ALS research. Nevertheless, assay-specific differences remain particularly relevant for NfL, a key prognostic biomarker. In Answer ALS, we therefore prioritized independently measured serum NfL over SomaScan-derived NfL, given reported differences in assay concordance. In our cross-platform comparison, Olink and SomaScan NfL measurements showed weak correlation (*r* = 0.06), whereas previous plasma studies reported substantially stronger concordance between Olink and Simoa (*r* > 0.90). Evidence that NfL proteoforms differ across biofluid compartments further underscores the importance of assay-specific molecular recognition when interpreting NfL measurements^46^.

Beyond predictive performance, the 41 PORTALS-prioritized proteins provide insights into biological processes associated with ALS progression. Cell-type expression analyses identified neural-enriched proteins, including NfL and GFRA1, alongside proteins preferentially expressed in skeletal muscle myonuclei, such as EDA2R. Protein interaction analysis further linked NfL and peripherin to an axonal transport module containing KIF5A, a motor protein genetically implicated in ALS^40^. Among the prioritized proteins, SPP1 showed elevated abundance in Answer ALS samples collected 12–24 months before death compared with samples from long-term survivors, consistent with previous associations between higher circulating SPP1 and shorter survival across four ALS cohorts^7^. Together, these observations suggest that PORTALS captures molecular signals associated with neuronal injury, skeletal muscle alterations and systemic responses to disease progression. Although these analyses provide biological context for the selected proteins, they do not establish their cellular origins in circulation or causal roles in ALS progression.

The association between proteomic aging and ALS survival provides another dimension of biological interpretation, implicating accelerated biological aging in poorer prognosis. Previous population-based studies have linked proteomic aging clocks to mortality and disease risk^47^. Using PORTALS-prioritized proteins, we developed a proteomic aging clock and found that a greater proteomic age gap was associated with a higher hazard of death across ALS cohorts after adjustment for chronological age. Notably, these associations persisted, although attenuated, after excluding NfL from the clock, indicating that the relationship between proteomic aging and survival was not solely driven by the inclusion of this established biomarker. These findings suggest that accelerated molecular aging, as reflected by an older proteomic age relative to chronological age, may be associated with shorter ALS survival and linked to the heterogeneity of disease prognosis. However, proteomic age gaps can also reflect disease-related protein changes and do not directly establish accelerated biological aging or its causal involvement in ALS progression. Further studies are needed to disentangle aging-related and disease-associated proteomic changes and determine whether accelerated biological aging contributes to faster ALS progression and shorter survival.

Another important contribution of PORTALS is its ability to leverage increasingly large and heterogeneous proteomic datasets for model development. Differences in proteomic technologies have historically limited the integration of ALS cohorts, restricting the sample sizes available for training prognostic models. By incorporating cross-platform translation, PORTALS enabled joint training across cohorts profiled using Olink, SomaScan and MS. In held-out patients, increasing the pooled training sample size from 68 to 690 patients improved the overall *C*-index from 0.647 to 0.723, with a progressively widening performance advantage over conventional models. These results demonstrate that PORTALS benefits from larger, harmonized training datasets, supporting its scalability through multi-cohort integration. More broadly, this approach provides a foundation for collaborative efforts to combine heterogeneous molecular datasets and further improve prognostic modeling in ALS.

Several considerations warrant further investigation before clinical implementation. First, although PORTALS demonstrated strong survival discrimination in UK Biobank, it tended to underestimate absolute survival, potentially reflecting differences in disease stage at blood collection. Whereas AMBRoSIA samples were obtained around diagnosis, most UK Biobank samples were collected before diagnosis. Future studies should evaluate calibration across disease stages and determine whether cohort- or stage-specific recalibration improves individualized survival estimates. Second, the longitudinal Answer ALS analysis demonstrated stronger survival discrimination using samples collected closer to death, suggesting that repeated proteomic measurements may provide opportunities for dynamically updating prognosis. Prospective longitudinal studies are needed to determine whether such updates improve prediction beyond baseline assessments. Third, the substantial gains in survival discrimination among patients with similar clinical and NfL-based risk estimates suggest a potential role for PORTALS in refining clinical trial stratification. Retrospective analyses of completed ALS trials could assess whether incorporating PORTALS-derived risk scores improves prognostic balance and reduces within-group survival heterogeneity beyond established stratification approaches. Ultimately, prospective validation in larger and more diverse patient populations, together with standardized assay workflows and evaluation of clinical utility, will be essential for translating PORTALS into routine clinical practice.

In summary, PORTALS establishes a generalizable and scalable framework for individualized ALS survival prediction by integrating clinical features and plasma proteomics through foundation model adaptation. By improving prognostic discrimination beyond established clinical predictors and biomarkers across heterogeneous cohorts, PORTALS advances the application of comprehensive plasma proteomics to precision prognosis and clinical trial design in ALS.

## Methods

### Study cohorts and survival outcome

We used AMBRoSIA for model development and Answer ALS, Tel Aviv and UK Biobank for external validation. Survival time was measured from the blood draw used for proteomic profiling to death from any cause^17,18^. Patients alive at their last follow-up were censored at that date. Where available, models included six clinical predictors comprising age at blood draw, sex, bulbar onset, diagnostic delay, ALS Functional Rating Scale-Revised (ALSFRS-R) total score and progression rate. Diagnostic delay was defined as the interval from symptom onset to diagnosis in months. Progression rate was calculated as (48 - ALSFRS-R score) divided by the interval from symptom onset to blood draw in months.

#### AMBRoSIA

AMBRoSIA is a prospective cohort of patients with motor neuron disease (MND) and controls recruited between 6 June 2017 and 6 December 2023. Blood was drawn at diagnosis. Plasma was profiled with the Olink Explore HT assay, giving 5,342 proteins as normalized protein expression. Proteomic data were available for 134 patients with MND and 24 healthy controls. Fifteen patients had no linked clinical record and one withdrew consent, leaving 118 with survival data. We excluded the nine patients with primary lateral sclerosis because of their much slower course. The development set comprised 109 patients (94 ALS, 14 progressive muscular atrophy, 1 other). The 24 healthy controls were used only in the case-control route of protein selection. All six clinical predictors were available. ALSFRS-R was missing in 13 patients and was imputed with the training-set median. Eighty-four patients (77%) died; median survival from blood draw was 22.6 months (95% CI 19.5-27.1) and median follow-up was 71.4 months (reverse Kaplan-Meier; data cut-off 30 March 2025).

#### Answer ALS

Answer ALS is a multicentre longitudinal study of ALS in the United States^19^. Blood was drawn at enrolment and at scheduled quarterly visits after diagnosis (TP1-TP5; median 3.2 months between consecutive visits). Plasma was profiled with the SomaScan v4.1 aptamer assay targeting 7,596 aptamers, and serum neurofilament light chain (NfL) was measured with the Siemens Atellica immunoassay. A blood draw was included when clinical variables, proteomics and serum NfL were all available at the same visit. This yielded 614 draws from 201 patients, comprising 187 draws at TP1, 134 at TP2, 129 at TP3, 95 at TP4 and 69 at TP5, with a median of three draws per patient. All six clinical predictors were available. Sex, bulbar onset and diagnostic delay were fixed for each patient; age, ALSFRS-R and progression rate were taken at each blood draw. A total of 105 patients (52%) died. From the first blood draw, median survival was 44.6 months and median follow-up 37.7 months.

#### Tel Aviv

Our analysis included 345 patients with ALS recruited at Tel Aviv Sourasky Medical Center, of whom 286 died during follow-up.^18^ In the original study, data-independent acquisition mass spectrometry (DIA-MS) quantified 2,866 serum proteins, of which 1,218 were retained after quality control and preprocessing.

#### UK Biobank

UK Biobank is a population-based cohort of approximately 500,000 participants recruited between 2006 and 2010^25^. Baseline plasma samples from approximately 54,000 participants were profiled using the Olink Explore platform as part of the UK Biobank Pharma Proteomics Project, with measurements available for 2,926 proteins. Using hospital records coded under ICD-10 category G12.2, we identified 309 participants with proteomic data. For external validation, we selected 59 participants whose first qualifying hospital record occurred within two years of baseline blood collection. Age and sex were the available clinical predictors for this analysis. Forty-five participants (76%) died, and median survival from blood draw was 37.8 months. Follow-up was administratively censored on 2 December 2024. For the separate data-scaling analysis, all 309 participants, including 261 who died, contributed as an additional training source. The four unavailable clinical predictors were imputed as described in the *Scaling analysis* section.

### Protein selection

We developed a two-stage method to select proteins for ALS survival prediction in AMBRoSIA. First, due to the relative small sample size, we applied the bootstrap screening for 5,342 Olink proteins with case-control, linear survival or nonlinear survival associations test. Second, we used Shapley attribution to identify candidate proteins that were most predictive in PORTALS. This procedure defined the PORTALS panel for external validation.

#### Step 1. Three-route bootstrap screening

We drew 1,000 bootstrap resamples, stratified by disease group for the case-control test and by event status for both survival tests. Within each route and resample, we applied Benjamini-Hochberg correction across all 5,342 proteins. A protein counted as selected at *q* < 0.05 in the case-control route or *q* < 0.05 in survival route. All three tests were adjusted for age, sex and the first ten principal components of the proteome.

Let *x* denote standardized protein abundance and *c* the covariate vector comprising age, sex and the first ten principal components of the standardized proteome.

**Case-control association.** We fitted the linear regression model

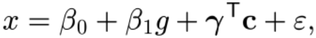

where *g* = 1 for patients with MND and *g* = 0 for healthy controls. We tested *H*_0_: *β*_1_ = 0 using a two-sided *t*-test. The coefficient *β*_1_ represents the adjusted difference in protein abundance between patients and controls, expressed in standard deviations.

**Linear survival association.** We fitted the Cox proportional hazards model for each protein:

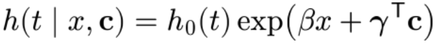

and tested *H*_0_: *β* = 0 using a chi-square test.

**Nonlinear survival association.** We extended the Cox model to include a quadratic protein term,

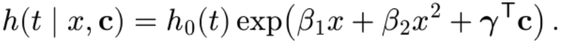

We tested *H*_0_: *β*_2_ = 0 using a likelihood-ratio test comparing models with and without the quadratic term, with a *χ*^2^ reference distribution and one degree of freedom. This test assessed whether a quadratic term improved model fit beyond the linear protein effect. Step 1 yielded 99 candidate proteins for evaluation in *Step 2*.

#### Step 2. Shapley-value based analysis

To keep only those that contribute to prediction, we developed *Step 2* to test whether a PORTALS model relied on each candidate more than on a random protein.

We randomly split the 109 patients 50 times into training, validation and test sets (70/10/20, stratified by event status). In each split, we trained a PORTALS model on three groups of inputs: the proteins associated with ALS or survival in that training set (*P* < 0.001 in any of the three tests in *Step 1*), the six clinical variables, and another 99 background proteins. The background proteins were drawn randomly once from the proteins that showed no association in any training set (*P* ≥ 0.01 throughout), and were the same in every split. For each test patient, we computed Shapley values for predicted risk, defined as the negative restricted mean survival time to 60 months. Let *φ_ijs_* denote the Shapley value of protein *j* for test patient *i* in split *s*. Protein importance was defined as the mean absolute Shapley value across the *n_s_* test patients:

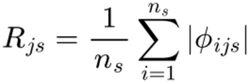

To account for differences across splits, we ranked each candidate protein’s importance relative to the background proteins within splits. Let *B* denote the number of background proteins. The candidate’s quantile *q_js_* was defined as the proportion of background proteins with lower importance, with ties counted as 0.5:

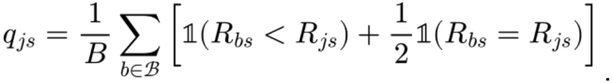

Here, 1(.) is the indicator function, which equals 1 when the specified condition holds and 0 otherwise. The candidate protein score (*Q_j_*) was its mean quantile across these splits:

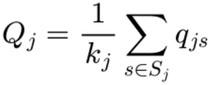

For each candidate protein *j*, we then constructed an empirical null distribution from the 99 background proteins. For each of the 99 background proteins, we randomly selected *k_j_* distinct splits and averaged its quantiles to obtain one null score. We repeated this sampling 200 times per background protein, yielding 19,800 null scores matched to *k_j_*. The one-sided empirical *P* value compared the candidate’s observed score *Q_j_* with these null scores:

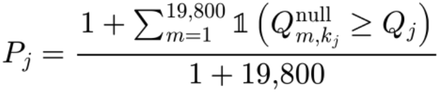

Here, 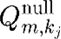 denotes the *m*-th null score generated using *k_j_* splits. Candidates with *P* < 0.05 were retained to form the final 41-protein PORTALS panel.

For internal performance evaluation in AMBRoSIA, protein selection was repeated independently within each training split using the three association tests and corresponding significance thresholds described in *Step 1*. Validation and test patients were excluded from protein selection. The final 41-protein panel was derived separately for external validation and downstream biological analyses. For the external cross-platform survival prediction, we used AART to translate SomaScan measurements from Answer ALS and mass-spectrometry measurements from Tel Aviv into the Olink representation. We retained proteins that AART translated reliably (*r* > 0.70, see **Cross-platform proteome translation**). Twelve non-NfL proteins passed for SomaScan and 12 for MS. In Answer ALS, we used serum NfL from the Siemens Atellica immunoassay in place of SomaScan plasma NfL, as Olink NfL measurements correlate strongly with Simoa (r > 0.90), whereas SomaScan NfL measurements show no correlation with Simoa (r = 0.00)^22,48^. In Tel Aviv, NfL was not quantified by mass spectrometry. We then used non-overlap AART to impute Olink NfL from other measured proteins.

To assess whether proteins selected for survival prediction had also been implicated in ALS by previous proteomic studies, we compared the PORTALS panel with ten previously reported ALS protein signatures^12,13,17,18^. We restricted each signature to proteins measured in AMBRoSIA and used all 5,342 measured proteins as the background. For each signature, we tested whether it contained more PORTALS proteins than expected by chance using a one-sided hypergeometric test. We report Benjamini–Hochberg-adjusted P values across the ten signatures.

### Cross-platform proteome translation

We used the Anchor-Aware Residual Translator (AART^20^) to translate SomaScan and MS protein measurements into the Olink representation. AART is a machine learning model that translates proteomic measurements across platforms. It combines linear mapping on matched proteins with PCA-based ridge regression of residual variation, using a protein-specific reliability gate to balance the two predictions.

AART was trained using reference samples with paired proteomic measurements. For SomaScan-to-Olink translation in Answer ALS, we trained AART using 3,976 paired samples from the China Kadoorie Biobank^33^. For MS-to-Olink translation in Tel Aviv, we used 88 paired MS and Olink samples from PEX-LC^34^, restricting the source measurements to 940 genes shared with Tel Aviv. We evaluated translation accuracy by comparing AART-predicted and measured Olink values in held-out reference samples. Proteins with *r* ≥ 0.70 were considered well translated.

### Predicting survival with TabPFN adaptation

PORTALS adapts TabPFN-3 to right-censored outcomes using three prediction heads^26^. The Horizon head predicts survival status at selected time points, the Rank head predicts relative survival ranks, and the Cox residual head predicts risk from martingale-residual targets. Let *x_i_* be the predictor vector, *T_i_* the observed time in months and *δ_i_* the event indicator (1 for death and 0 for censoring). We developed the Horizon head for PORTALS. The Rank head adopts the complete-rank target for right censored data^49^, and the Cox residual head adapts the residual regression and Breslow calibration^50^.

**Horizon head.** We developed horizon-specific classification tasks inspired by the survival-stacking framework^51^. Each task predicted whether a patient survived beyond a specified horizon, allowing TabPFN to learn a separate relationship between the predictors and survival status at each time point. Let *h_1_* < … <*h_K_* denote the retained horizons. At horizon *h_k_*, the training label *y_ik_* was defined by the observed follow-up and event status:

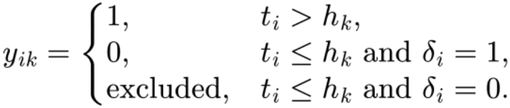

We fine-tuned each classifier for up to 100 epochs with learning rate 2×10^-5^, weight decay 0.01 and early stopping on validation AUROC, with a patience of eight epochs. At each horizon, the classifier’s positive-class probability provided a raw estimate of survival beyond that horizon:

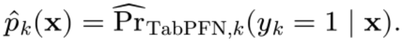

For each patient, we combined the horizon-specific survival probabilities into a non-increasing survival curve, 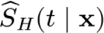 using weighted isotonic regression^52^ with *S*(0|*x*) = 1 :

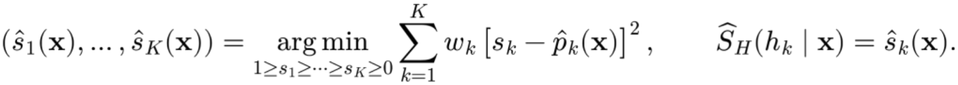

Beyond the final retained horizon ℎ*_K_*, we extended this curve using the survival function from a ridge-penalized Cox model denoted by 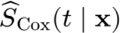

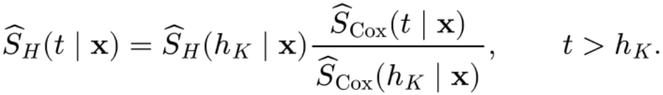

**Rank head.** Following Guan et al.^49^, we constructed a continuous ranking target based on pairwise comparisons of survival times. For uncensored patients, the relative rankings were determined directly from their observed survival times. For patients with censored outcomes, we estimated the probabilities of earlier death using the Kaplan-Meier survival curve fitted on the training set. These pairwise probabilities were summed to obtain each patient’s rank score, with higher scores indicating shorter survival. We then fine-tuned the TabPFN to predict the normalized rank score. After that, we fitted a Cox model on the training set to convert predicted rank scores into survival curves over the full prediction period. For a new patient, let *z*(*x*) denotes the standardized TabPFN rank prediction. With fitted Cox coefficient 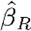 and cumulative baseline hazard 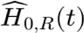, survival was estimated by:

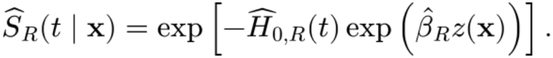

**Cox residual head.** We calculated martingale residuals^53^ as targets for TabPFN regression. We first estimated the baseline cumulative hazard in all the training individuals by assuming the same risk for all patients. For patients who died, the residual was 1 minus the cumulative hazard at death. For censored patients, it was the negative cumulative hazard at their last follow-up:

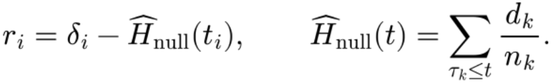

Here, *d_k_* and *n_k_* denote the number of deaths and patients at risk at training death time *tau_k_*. We fine-tuned the TabPFN regressor to predict these residuals. As in the Rank head, we converted predicted scores into survival curves using a proportional hazards model.

We combined the three PORTALS prediction heads with equal weights. For discrimination, each member’s risk score was standardized to zero mean and unit variance and the standardized scores were averaged,

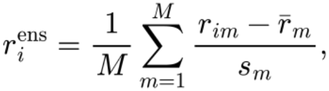

where *r_im_* is the risk score of member *m* for patient *i*, and *r̄_m_* and *s_m_* are its mean and standard deviation.

### Benchmarking methods, evaluation metrics and statistical tests

We benchmarked PORTALS against penalized Cox proportional hazards regression (CoxPH), DeepSurv^29^ and a flexible parametric (Royston–Parmar) spline model (Spline)^5^. CoxPH and DeepSurv both assume proportional hazards^54^. CoxPH modeled log risk as a linear function of the predictors, whereas DeepSurv modeled it with a neural network. Both were fitted by maximizing the Cox partial likelihood with model-specific regularization (L2 penalty for DeepSurv; elastic net for CoxPH). For the Spline model, we followed the published ENCALS model^5^. ENCALS predicts survival from symptom onset, whereas our study measured survival from blood collection. We therefore adopted its fractional-polynomial transformations of the available clinical predictors and restricted cubic spline specification for the baseline log cumulative odds, and re-estimated them in our training data.

We evaluated overall performance using Harrell’s concordance index (*C*-index) and the integrated Brier score (IBS). For a patient *i*, let *T_i_* denotes the observed follow-up time, *δ_i_* indicates death (1) or censoring (0), and 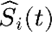 denotes predicted survival. We measured survival risk defined as negative restricted mean survival time to 60 months:

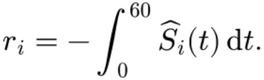

A *C*-index of 0.5 indicates chance-level ranking and 1 indicates perfect ranking. The IBS measures the average squared error in predicted survival probabilities over follow-up. Lower values indicate more accurate predictions. The Brier score measures the squared error between predicted survival probability and observed survival status. We averaged this score over the evaluation interval [*t*_1_, *t*_2_] using 15 equally spaced time points. Lower IBS indicates more accurate survival estimation.

We further reported time-dependent AUROC and AUPRC. At each horizon *h*, we defined patients who died by that time as cases and those followed beyond it as controls. We ranked patients by predicted mortality 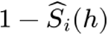. From these rankings, we calculated time-dependent AUROC and AUPRC. We applied the inverse probability of censoring weighting to IBS, AUROC and AUPRC.

We compared PORTALS with each baseline model using 500 paired bootstrap resamples. In each resample, we drew patients with replacement and evaluated both models on the same patients. In AMBRoSIA, resampling was performed within each of the test splits and the metric was averaged across splits. In Answer ALS, patients were resampled separately within each visit for visit-specific analyses. For overall performance estimates, patients were resampled with all their available blood draws retained together, and performance metrics were averaged across visits within each bootstrap replicate. For each comparison, we estimated the standard error of the paired performance difference from 500 patient-level bootstrap resamples. Two-sided *P* values were calculated using a normal approximation, with the observed performance difference divided by its bootstrap standard error.

### External validation

For each external cohort, we trained PORTALS and all benchmark models in AMBRoSIA using the same cohort-specific set of clinical and proteomic predictors. The Answer ALS and Tel Aviv models each included six clinical variables, 12 platform-specific non-NfL proteins and NfL. For UK Biobank, where ALS-specific clinical variables were unavailable, we used age and sex as clinical predictors. To maintain consistency across proteomic platforms, we restricted the protein inputs to the intersection of the Answer ALS and Tel Aviv transfer panels. This yielded eight proteins (EDA2R, FABP4, GDF15, GFRA1, IGFBP6, NfL, SPP1 and TNFRSF12A), all directly measured using Olink in UK Biobank.

### Prediction among patient pairs with similar clinical and NfL risk

We tested whether full PORTALS could better identify which of two patients died earlier when clinical features and NfL gave them similar predicted risks. We defined similarity using the risk score from PORTALS (Clin. + NfL), or PORTALS (Age + Sex + NfL) in UK Biobank. We compared full PORTALS with PORTALS (Clin. + NfL), PORTALS (Clin.) and NfL alone. For PORTALS models, we used the 60-month risk scores described above. For NfL alone, we used Olink NfL in AMBRoSIA and UK Biobank, serum NfL in Answer ALS and the inferred NfL value in Tel Aviv. Within each test set, we standardized the PORTALS (Clin. + NfL) scores and ranked all pairs by the absolute difference between their scores. We first selected the 10% of pairs with the closest scores, then expanded the analysis in 10-percentage-point increments until all pairs were included. At each cutoff, we evaluated only pairs in which one patient had an observed death and the other was known to have survived at least 12 months longer.

For each model, we calculated the proportion of eligible pairs in which the patient who died earlier received the higher risk score. We reported the gain in concordance as Δ*C* = *C*_PORTALS_ - C_Comparator_. A positive value indicates that full PORTALS correctly ranked a larger proportion of pairs.

### Prediction with longitudinal proteomics profiles

Answer ALS provided longitudinal proteomic measurements across up to five visits. We used these repeated measurements to ask whether PORTALS, trained on a single blood draw per patient in AMBRoSIA, could better identify patients with shorter survival as samples were collected closer to death. At each visit, we updated the prediction using the clinical and protein measurements from that visit.

We grouped case draws by the time from blood collection to death using four intervals of 6–<12, 12–<24, 24–<36 and 36–<48 months. For every interval, controls were draws from patients who survived at least 48 months after collection. Among the 614 draws from 201 patients, the four case groups comprised 27 patients (33 draws), 42 (72 draws), 40 (72 draws) and 37 (60 draws), respectively. The shared control group comprised 31 patients (78 draws).

Within each interval, we compared the AUROCs of full PORTALS and clinical-only PORTALS using a one-sided paired bootstrap test with 2,000 patient-level resamples. We also compared the proteins’ average expression between case and control draws using Benjamini-Hochberg correction across proteins within each interval.

### Cell-type, disease-marker and network analyses

The HPA v25.1 single-cell-type resource was used to annotate 40 mapped panel proteins across 154 cell types^36^. A gene is considered to have an enhanced expression in a cell type if its expression reached at least 1 normalized count per million (nCPM) and was at least four times its mean expression across the other 153 cell types. We grouped genes with similar fold-change profiles using complete-linkage hierarchical clustering^55^. The number of clusters was determined by the highest mean silhouette width (0.157) yielding 9 clusters. We combined the 15 HPA cell-type groups into ten non-overlapping lineages. We tested whether genes in each cluster showed enhanced expression in particular cell lineages more often than expected by chance. For each cluster and lineage, we counted the cell types in which each gene showed enhanced expression and summed these counts across the genes in the cluster. We compared this count with those from 100,000 random sets drawn from the 5,120 HPA-mapped AMBRoSIA proteins. The Benjamini–Hochberg-adjusted *P*-values were reported for all 90 cluster–lineage comparisons

We compared the PORTALS panel with the known disease markers studied in proteome-phenome atlas^10^. For the 660 incident diseases studied, each signature comprised the 30 highest-ranked proteins. We restricted the comparison to the 2,819 proteins measured in both studies, which included 25 of the 41 PORTALS proteins. We tested overlap with each disease signature using a one-sided hypergeometric test and report Benjamini–Hochberg-adjusted P values across the 660 diseases.

We used the human STRING v12.0 protein association network to identify modules containing PORTALS proteins and characterize their biological functions^56^. We removed text-mining evidence, recalculated the combined STRING scores and retained high-confidence associations with scores above 700 resulting in a network containing 12,538 proteins and 132,858 associations. We smoothed this network using a random walk with a restart probability of 0.5, symmetrized the resulting pairwise similarities and retained the 10% of protein pairs with the highest scores. We then applied Louvain clustering^57^ to the weighted network and used the finest partition, which yielded 1,416 modules. We used a one-sided hypergeometric test to determine whether each module contained more PORTALS proteins than expected by chance. Four modules showed nominal enrichment at *P* < 0.05.

To characterize the four modules, we used one-sided hypergeometric tests to assess whether the proteins in each module were enriched for Gene Ontology terms^58^ (biological process, molecular function and cellular component) or Reactome pathways^59^, using all 12,538 network proteins as the background.

### Protein-ageing clock model and survival association

Of the 41 PORTALS panel proteins, 16 were unavailable on the Olink Explore platform used in UK Biobank. Of the remaining 25 proteins, six (IFI30, CA14, CALCA, RIPK4, PM20D1 and DTNB) were unavailable in Answer ALS. We therefore retained 19 proteins, including NfL, that were available across all four cohorts. We trained a ridge regression model using these 19 proteins to predict chronological age in 41,185 UK Biobank participants and evaluated its performance using fivefold cross-validation. We then applied the trained model to AMBRoSIA, Answer ALS and Tel Aviv. Following previous work^47,60^, we defined the protein-age gap as protein-predicted age minus chronological age. Within each ALS cohort, the gap was adjusted for chronological age and standardized. In Answer ALS, these steps were performed separately at each visit. Age-adjusted Cox models estimated the hazard ratio for death per standard deviation increase in the gap, separately for women and men. Cohort-specific estimates were combined separately for women and men using DerSimonian-Laird random-effects meta-analysis^61^. To assess how much the association depended on NfL, we further retrained the clock with the remaining 18 proteins and repeated the survival analysis.

### Scaling analysis by integrating multi-cohort into training data

We tested whether increasing the number of training samples improved survival prediction. We generated 20 random splits, reserving approximately half of each cohort (Answer ALS and Tel Aviv) for testing in each split. The remaining patients were combined with 109 AMBRoSIA patients and all 309 UK Biobank participants with ALS and proteomic data to form a larger training set (*n* = 690). For Answer ALS patients selected for training, all available blood draws were included. Within each split, the test sets remained fixed across training sizes and comprised 101 Answer ALS patients evaluated at their first available blood draw and 173 Tel Aviv patients. Survival was measured from blood draw to death or censoring in all four cohorts.

Models were trained on 10%, 25%, 50%, 75% and 100% of the combined training pool, corresponding to 68, 172, 344, 518 and 690 patients. All models used NfL and 17 additional PORTALS proteins that were well translated to the Olink scale on at least one platform (SomaScan or MS, AART *r* ≥ 0.7). We also trained a TabPFN on AMBRoSIA proteomics, age, and sex to impute unavailable clinical features in UK Biobank.

PORTALS was compared to other models using *C*-index, IBS and 36-month AUROC. We compared PORTALS with the strongest baseline using a two-sided paired *t*-test. To test whether the C-index advantage increased with training size, we estimated the slope of the difference against the training fraction within each split and used a one-sided *t*-test to assess whether the mean slope exceeded zero.

## Data availability

The AMBRoSIA^24^ and Tel Aviv ALS^18^ proteomic datasets have been described in their respective original publications and are available from the corresponding investigators upon reasonable request. The Answer ALS dataset is accessible through the Answer ALS Data Portal (https://dataportal.answerals.org/) upon application and approval. UK Biobank data are available to approved researchers through the UK Biobank data access process (https://www.ukbiobank.ac.uk/). This study was conducted under UK Biobank application number 101835.

## Code availability

The source code for PORTALS, including model training, survival prediction and evaluation, is available at https://github.com/saizhanglab/PORTALS. AART is available at https://github.com/saizhanglab/AART.

## Acknowledgments

This study was supported by the Motor Neurone Disease Association (894-791 to J.C.-K. and S.Z.), the Packard Center for ALS Research (to S.Z.) and the Target ALS Foundation (DD-2025-C2-L2 to J.C.-K. and S.Z.). We thank the members of the PRIMALS TLV ALS Consortium for establishing the Tel Aviv ALS cohort, conducting mass spectrometry analyses and processing the proteomic data. We are grateful to all study participants for their invaluable contributions to this research.

## Author contributions

Y.C. and S.Z. conceived and designed the study. Y.C. developed PORTALS and conducted the computational analyses. H.K., I.M. and E.H. contributed clinical and proteomic data from the Tel Aviv ALS cohort. M.W., A.S. and J.C.-K. contributed clinical and proteomic data from the AMBRoSIA cohort. Y.C., M.W., A.S., H.K., I.M., Y.W., A.L., P.G., E.H., P.J.S., J.C.-K. and S.Z. contributed to data interpretation. S.Z. supervised the study. Y.C. and S.Z. drafted the manuscript with input from all authors.

## PRIMALS TLV ALS Consortium

Vivian Drory, Dganit Melamed-Kadosh, Tamar Ziv, Arie Admon, Hadar Klimovski, Iddo Magen, Yahel Cohen, Nancy S. Yacovzada, Yehuda Matan Danino, Marcel Weinreich, Elham Alhathli, and Johnathan Cooper-Knock.

## Supplementary figures

**Supplementary Figure 1.**
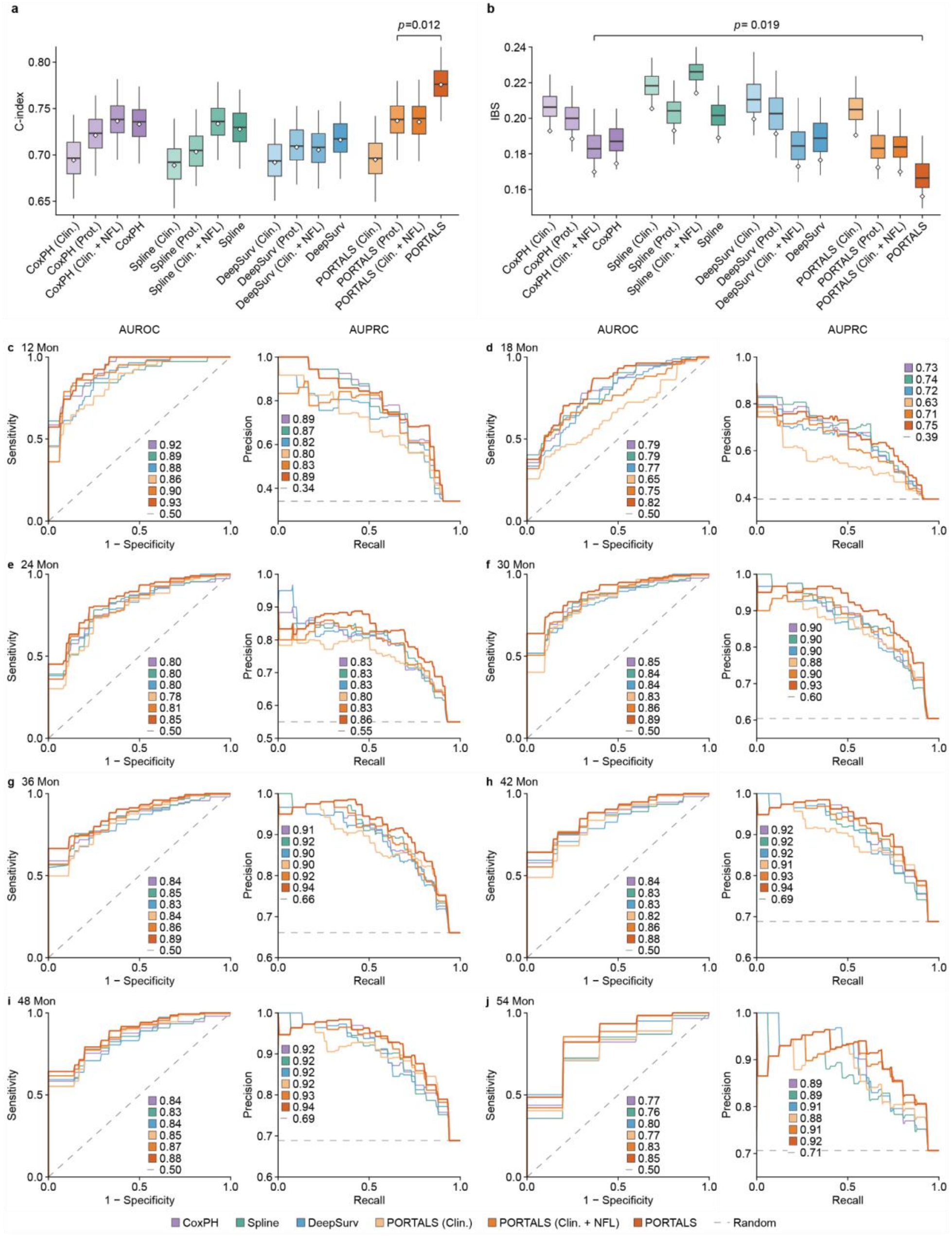
Survival prediction by model and input set in AMBRoSIA. **a,b,** *C*-index (**a**) and IBS over 12–48 months (**b**) for CoxPH, Spline, DeepSurv and PORTALS using the indicated clinical and protein inputs. Metrics were averaged across 50 held-out test splits. Boxes show the median and interquartile range across 500 paired bootstrap replicates, and whiskers mark the 2.5th and 97.5th percentiles. Brackets indicate two-sided paired bootstrap tests across replicates. **c–j,** ROC and precision–recall curves for death within 12, 18, 24, 30, 36, 42, 48 and 54 months, respectively. Curves account for censoring by inverse probability weighting. Legends give AUROC and AP, labelled AUPRC in the plots. Dashed lines indicate chance discrimination in ROC plots and the weighted event fraction in precision–recall plots.

**Supplementary Figure 2.**
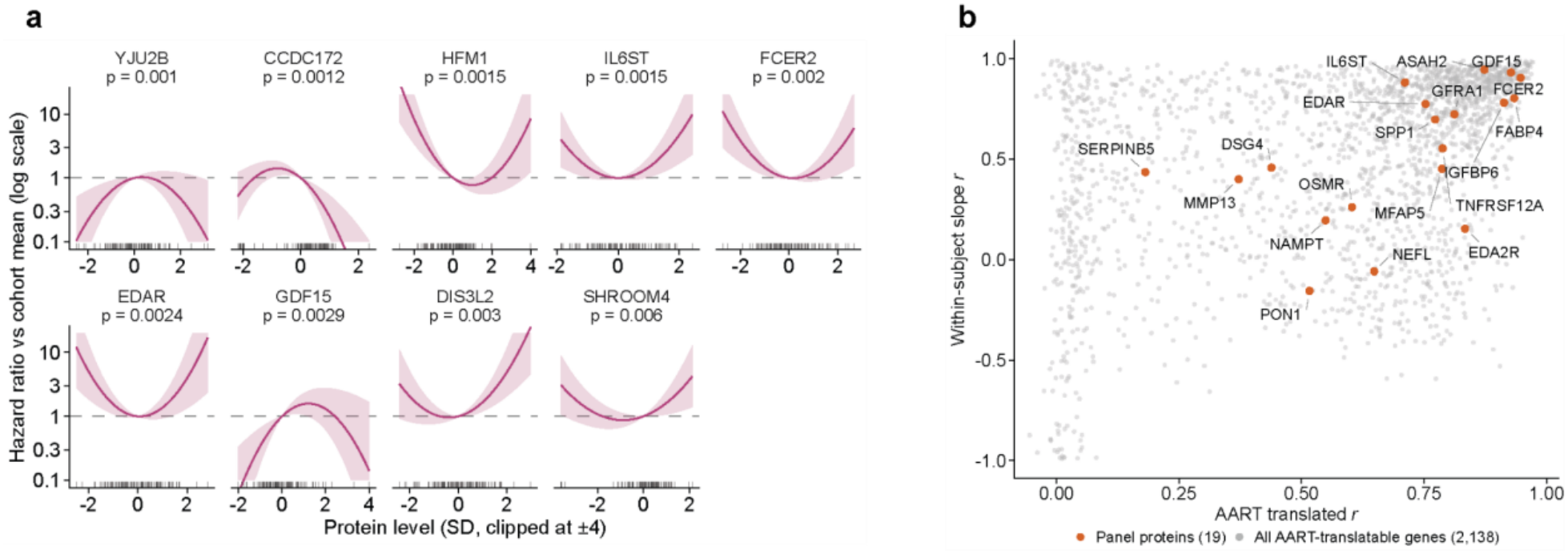
Nonlinear associations of plasma proteins with survival and preservation of longitudinal protein changes after cross-platform translation. **a,** Nonlinear associations with survival for nine proteins selected through the quadratic screening test in AMBRoSIA. Curves show adjusted hazard ratios relative to the cohort mean protein level, with shaded 95% confidence intervals. Tick marks show observed standardized protein levels. Labels give nominal likelihood-ratio *P* values for adding the quadratic term. **b,** Each point represents one protein. The horizontal axis shows the correlation between AART-translated and measured Olink levels in held-out China Kadoorie Biobank samples. The vertical axis shows how closely translation preserved changes over time in Answer ALS, measured as the correlation across participants between individual slopes estimated from the original SomaScan values and the translated values. Orange highlights 19 PORTALS proteins among 2,138 translatable proteins.

**Supplementary Figure 3.**
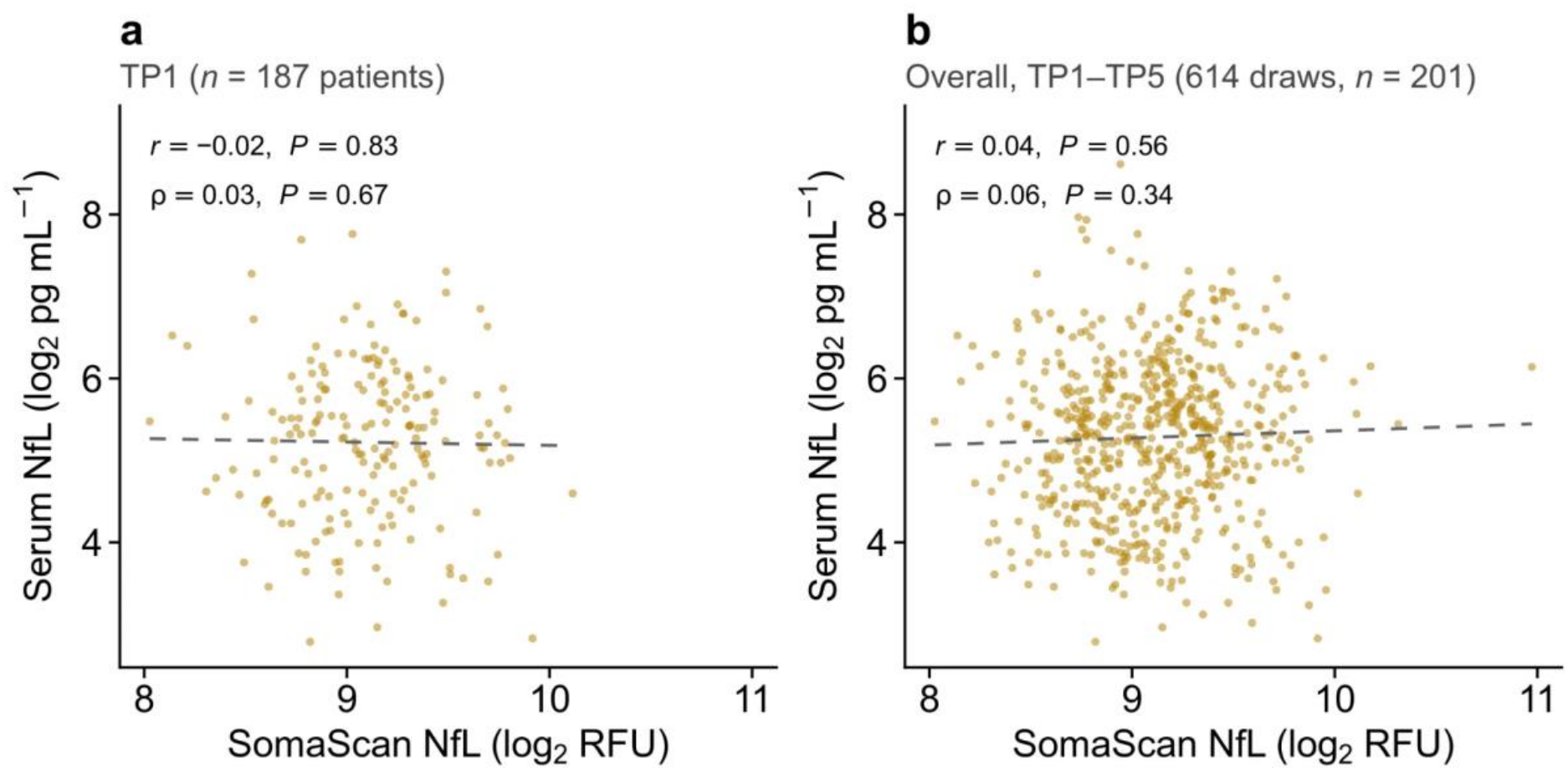
Correlation between SomaScan and immunoassay measurements of NfL in Answer ALS. **a,** Paired measurements at the first visit (TP1, 187 patients). **b,** Paired measurements across all five visits (TP1–TP5, 614 blood draws from 201 patients). Each point represents one blood draw. The horizontal axis shows plasma NfL measured by SomaScan in log₂ relative fluorescence units (RFU). The vertical axis shows serum NfL measured with the Siemens Atellica immunoassay in log₂ pg ml⁻¹. Dashed lines show linear fits. Pearson’s *r* and Spearman’s ρ are shown with their respective *P* values.

**Supplementary Figure 4.**
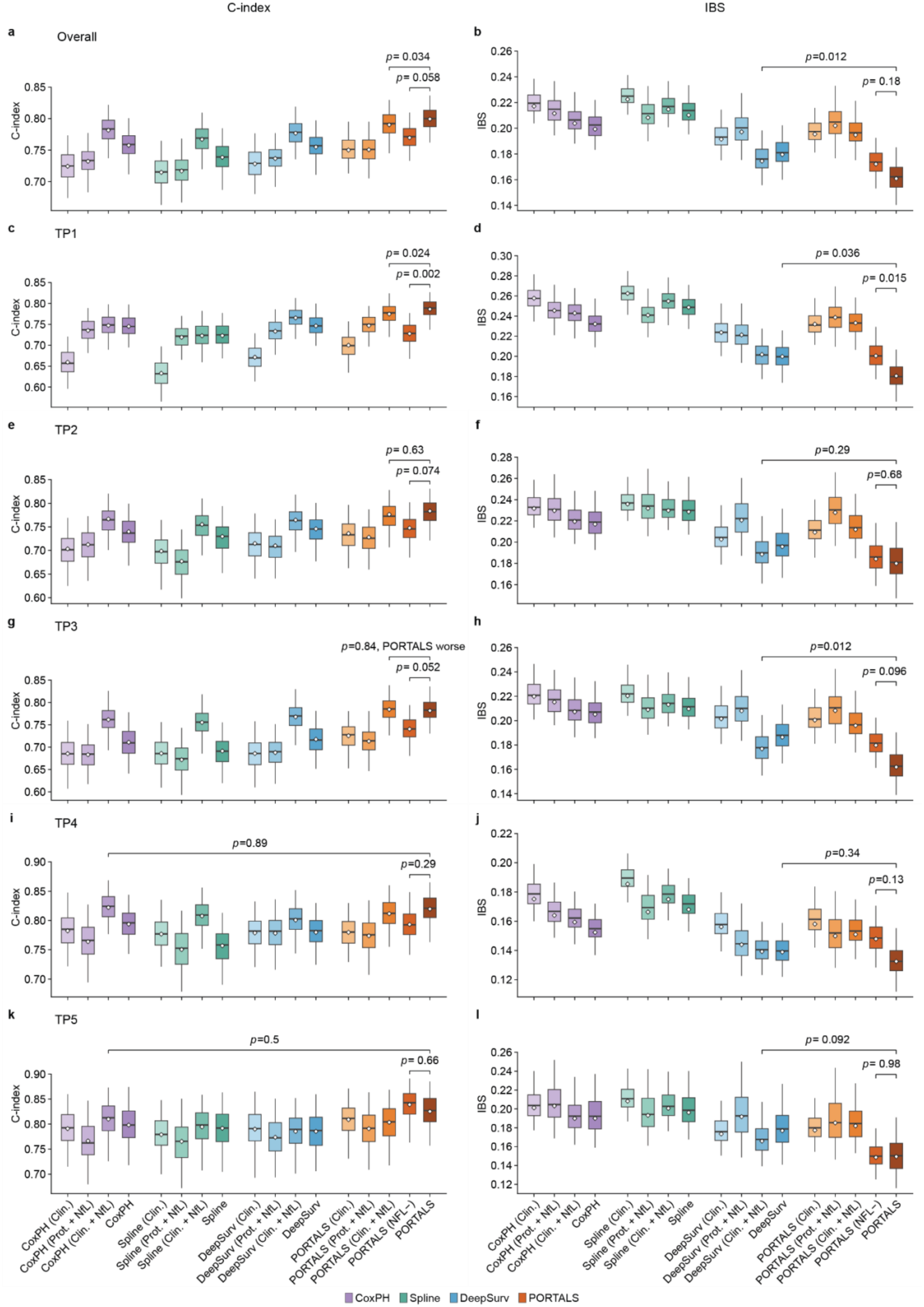
Survival prediction by visit and model input set in Answer ALS. **a,b,** *C*-index and IBS over 6–48 months, averaged across five visits in 201 patients with 614 blood draws. **c–l,** Corresponding estimates at visits 1–5, with *C*-index on the left and IBS on the right. Input sets are indicated below each model. NfL was measured in serum. PORTALS (NfL−) included clinical variables and 12 AART-translated proteins, whereas full PORTALS additionally incorporated independently measured serum NfL. For visit-specific estimates, patients were resampled within each visit. For the overall estimates, patients were resampled with all their draws retained together. Boxes show the median and interquartile range, whiskers the 2.5th and 97.5th percentiles and diamonds the mean across 500 paired bootstrap replicates. Brackets indicate pairwise comparisons with full PORTALS. Two-sided P values were calculated using a normal approximation with bootstrap-estimated standard errors.

**Supplementary Figure 5.**
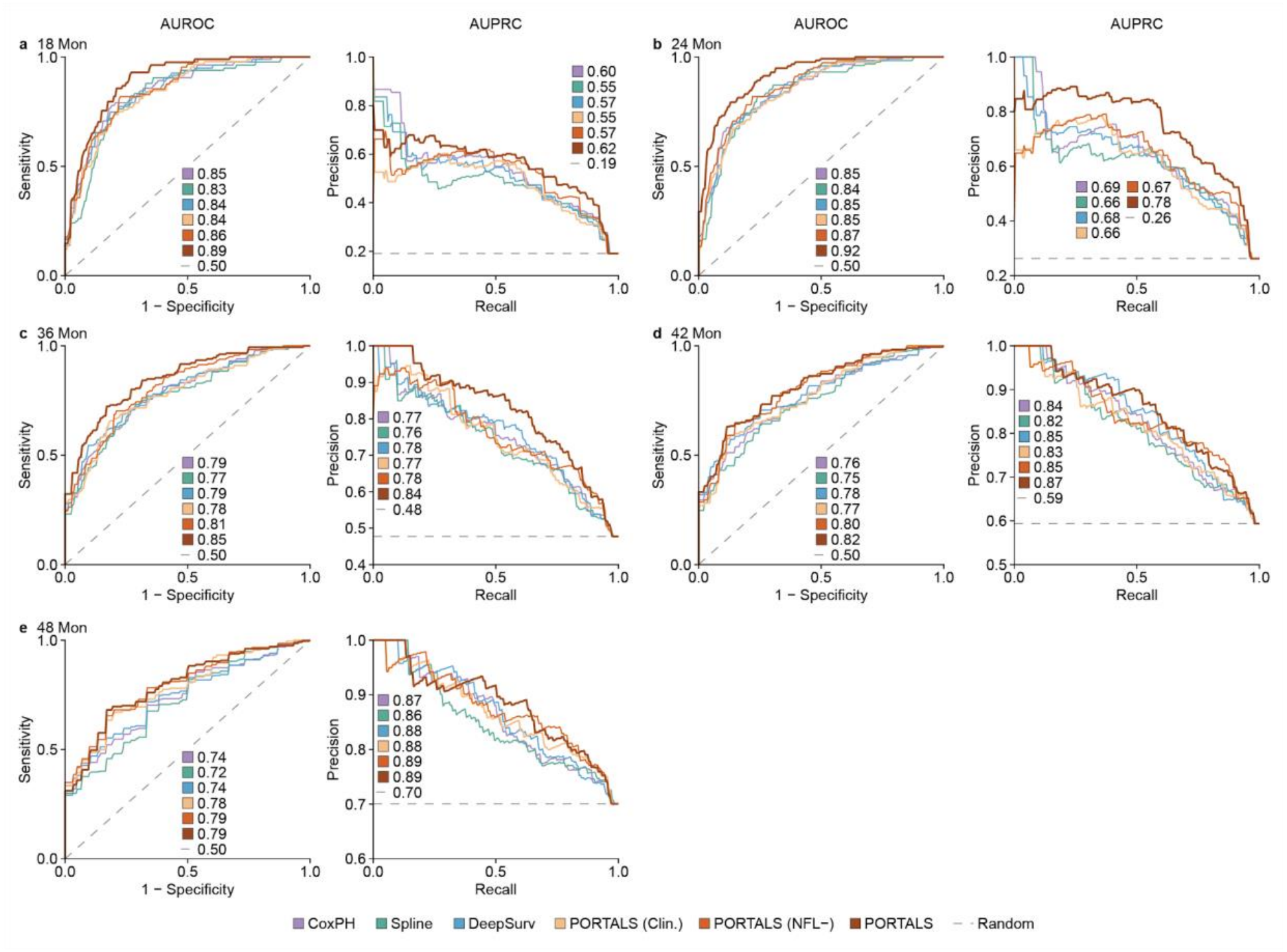
Time-dependent discrimination across Answer ALS visits. **a–e,** ROC and precision–recall curves for death within 18, 24, 36, 42 and 48 months of blood collection, respectively. Each curve is the equal-weight average of five visit-specific curves estimated using inverse probability of censoring weights. Legends give mean visit-specific AUROC and AUPRC. Dashed lines indicate chance discrimination in ROC plots and the mean weighted event fraction in precision–recall plots. PORTALS (NfL−) used clinical variables and the 12 translated plasma proteins. Full PORTALS also included serum NfL.

**Supplementary Figure 6.**
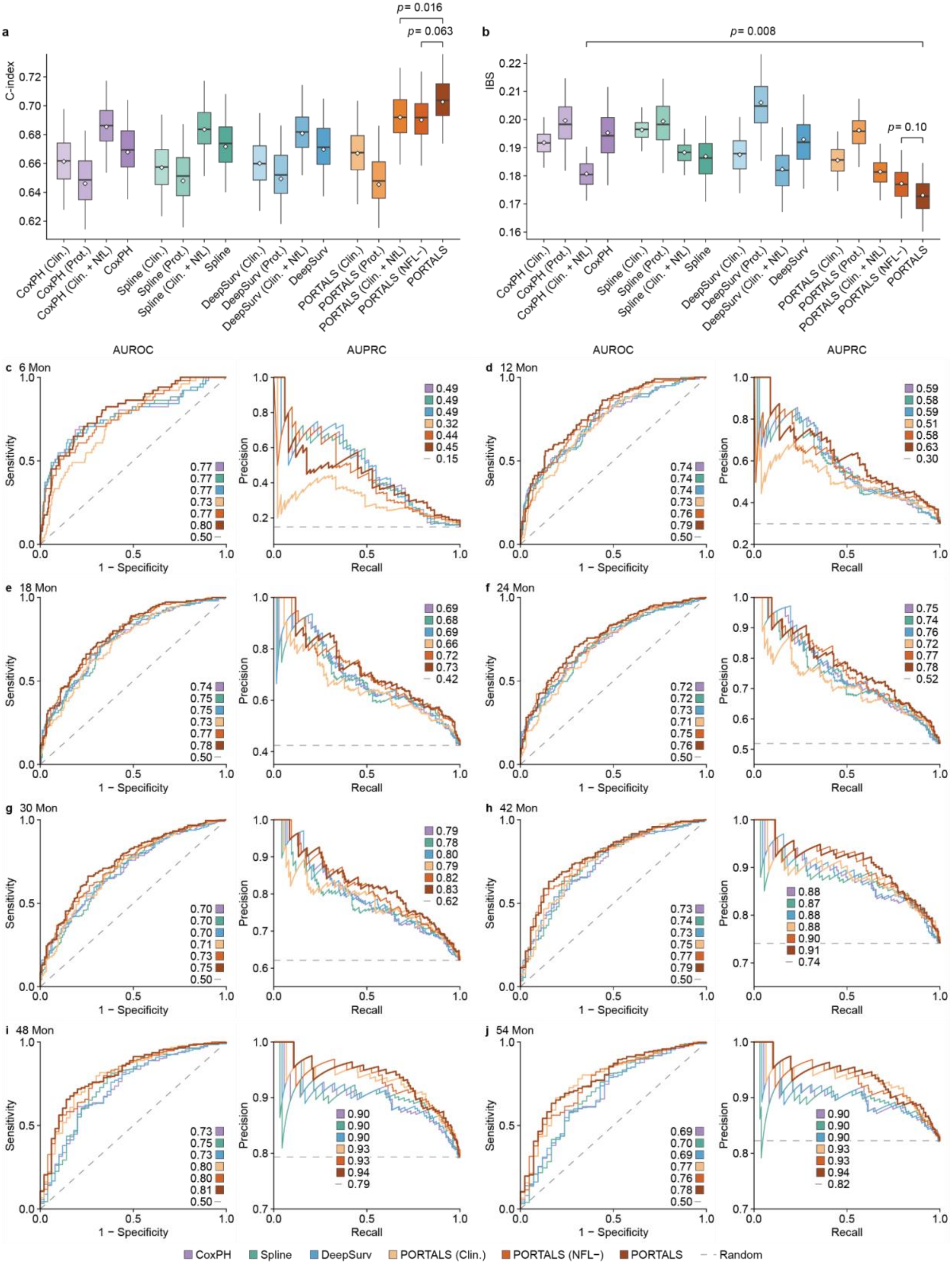
Survival prediction by model, input set and prediction horizon in Tel Aviv. **a,b,** *C*-index and IBS over 6–48 months for the indicated models and input sets in 345 patients. NfL denotes the Olink-referenced value inferred from the mass-spectrometry profile. PORTALS (NfL−) included clinical variables and 12 translated proteins but excluded inferred NfL. Boxes show the median and interquartile range, whiskers the 2.5th and 97.5th percentiles and diamonds the mean across 500 paired patient-bootstrap replicates. Brackets indicate two-sided paired bootstrap tests across replicates. **c–j,** Censoring-weighted ROC and precision–recall curves for death within 6, 12, 18, 24, 30, 42, 48 and 54 months, respectively. Legends give AUROC and AUPRC. Dashed lines indicate chance discrimination and the weighted event fraction, respectively.

**Supplementary Figure 7.**
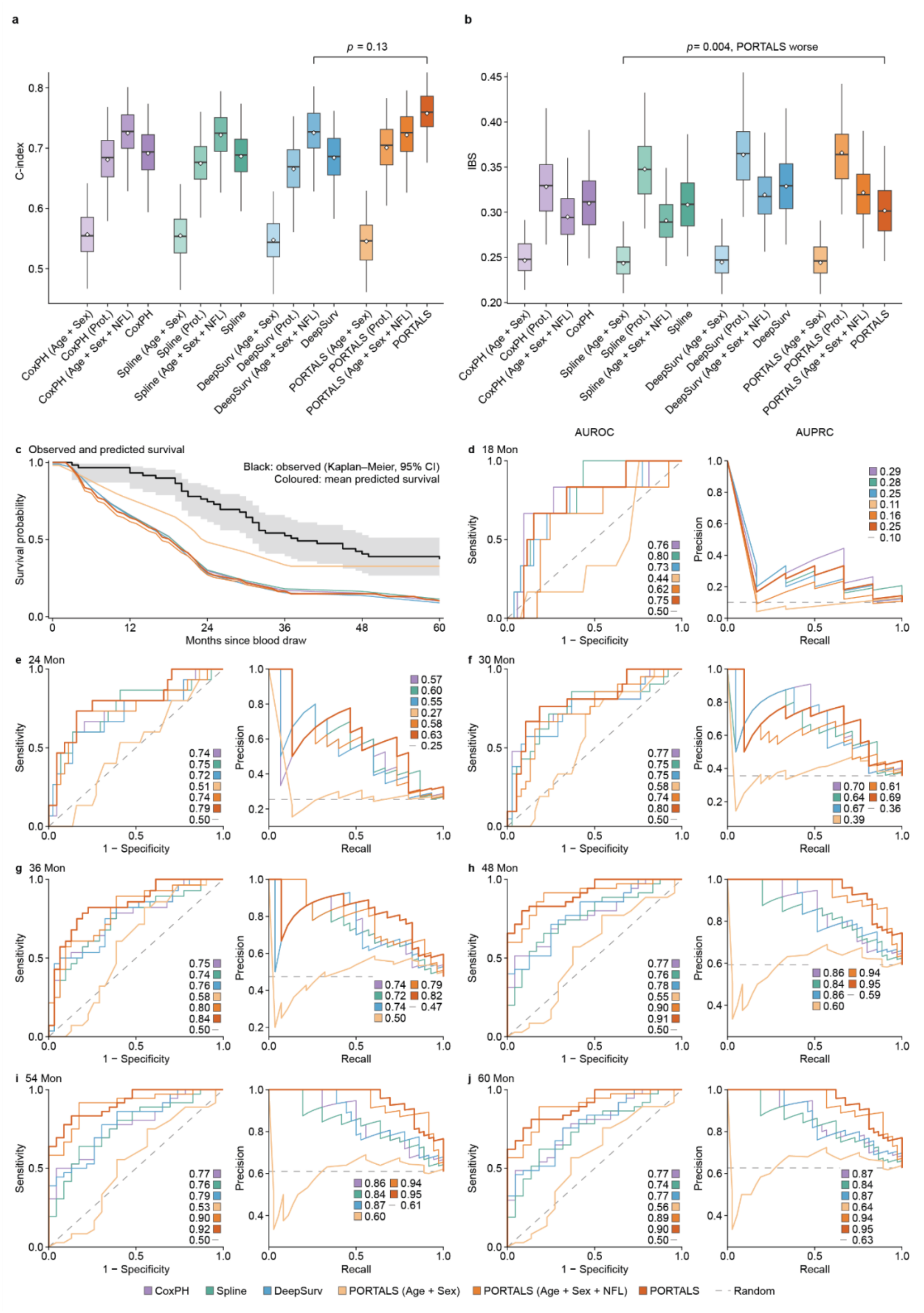
Survival discrimination and agreement between observed and predicted survival in UK Biobank. **a,b,** *C*-index and IBS over 6–48 months in 59 UK Biobank participants, with age and sex as the available clinical predictors. Boxes show the median and interquartile range, whiskers the 2.5th and 97.5th percentiles and diamonds the mean across 500 paired patient-bootstrap replicates. Brackets indicate two-sided paired bootstrap tests across replicates. **c,** Observed survival after blood collection (black Kaplan–Meier curve with shaded 95% confidence interval) and mean survival predicted by each model (coloured curves). **d–j,** Censoring-weighted ROC and precision–recall curves for death within 18, 24, 30, 36, 48, 54 and 60 months, respectively. Legends give AUROC and AP. Dashed lines indicate chance discrimination and the weighted event fraction, respecti*v*ely.

**Supplementary Figure 8.**
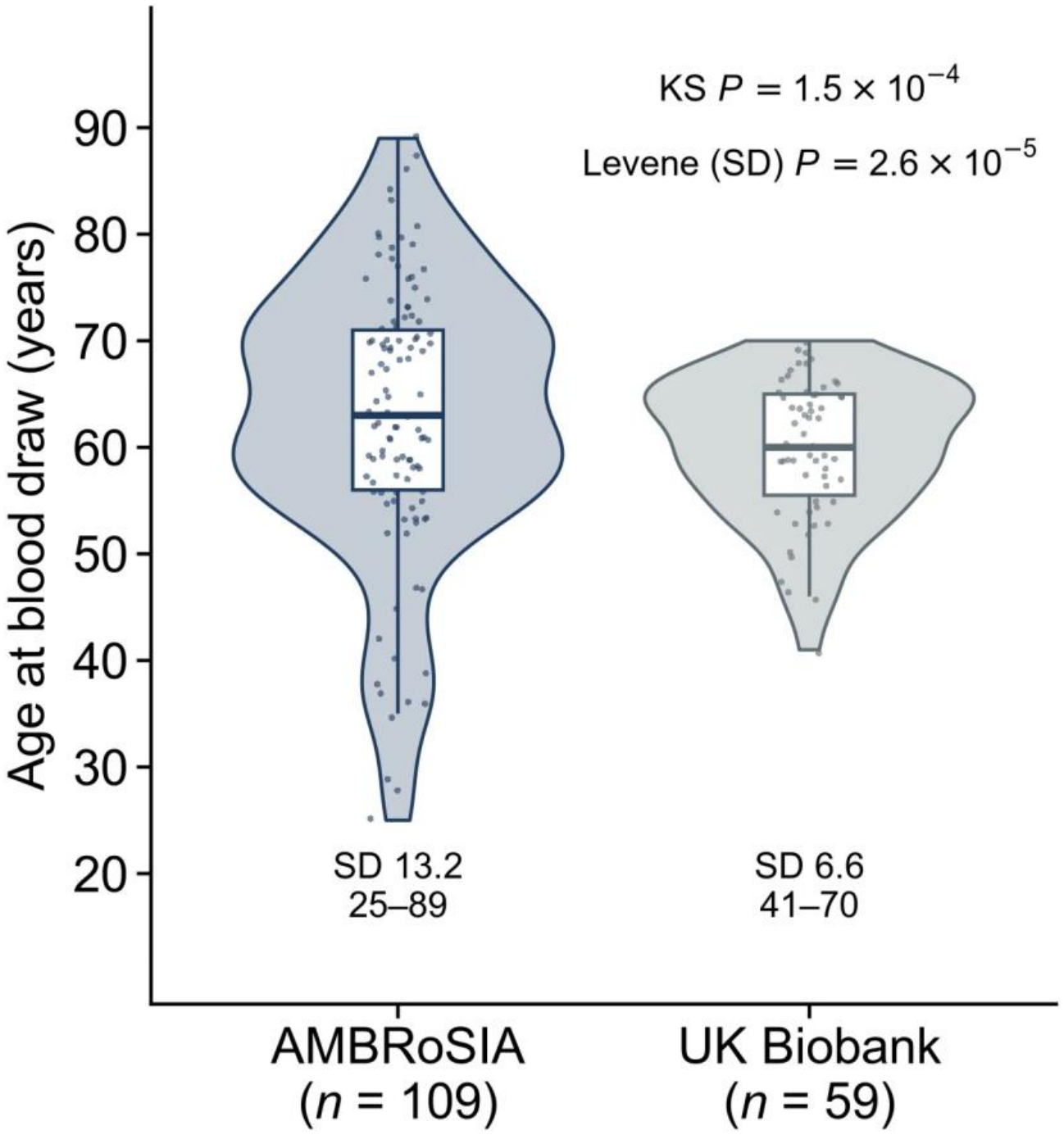
Age at blood d*r*aw in AMBRoSIA and UK Biobank. Violin plots show the age distributions in AMBRoSIA (n = 109) and the UK Biobank validation cohort (n = 59). Each point represents one participant. Boxes show the interquartile range and horizontal lines indicate medians. Median age was 63 years in AMBRoSIA (SD, 13.2 years, range, 25–89 years) and 60 years in UK Biobank (SD, 6.6 years, range, 41–70 years). We compared age ranks using the Mann–Whitney U test (*P* = 0.028), age distributions using the two-sample Kolmogorov–Smirnov test (*P* = 1.5 × 10⁻⁴) and age variances using Levene’s test (*P* = 2.6 × 10⁻⁵).

## References

1. Chiò, A. et al. Prognostic factors in ALS: A critical review. Amyotroph Lateral Scler 10, 310– 323 (2009).

2. Cooper-Knock, J. et al. Clinico-pathological features in amyotrophic lateral sclerosis with expansions in C9ORF72. Brain 135, 751–764 (2012).

3. van Eijk, R. P. A. et al. Refining eligibility criteria for amyotrophic lateral sclerosis clinical trials. Neurology 92, e451–e460 (2019).

4. Kimura, F. et al. Progression rate of ALSFRS-R at time of diagnosis predicts survival time in ALS. Neurology 66, 265–267 (2006).

5. Westeneng, H.-J. et al. Prognosis for patients with amyotrophic lateral sclerosis: development and validation of a personalised prediction model. Lancet Neurol. 17, 423–433 (2018).

6. Zhao, Y. et al. Gene expression signatures from whole blood predict amyotrophic lateral sclerosis case status and survival. Nat. Commun. 16, 9631 (2025).

7. Månberg, A. et al. Altered perivascular fibroblast activity precedes ALS disease onset. Nat. Med. 27, 640–646 (2021).

8. Oh, H. S.-H. et al. Plasma proteomics links brain and immune system aging with healthspan and longevity. Nat. Med. 31, 2703–2711 (2025).

9. Imam, F. et al. The Global Neurodegeneration Proteomics Consortium: biomarker and drug target discovery for common neurodegenerative diseases and aging. Nat. Med. 31, 2556– 2566 (2025).

10. Deng, Y.-T. et al. Atlas of the plasma proteome in health and disease in 53,026 adults. Cell 188, 253–271.e7 (2025).

11. Carrasco-Zanini, J. et al. Proteomic signatures improve risk prediction for common and rare diseases. Nat. Med. 30, 2489–2498 (2024).

12. Chia, R. et al. A plasma proteomics-based candidate biomarker panel predictive of amyotrophic lateral sclerosis. Nat. Med. 31, 3440–3450 (2025).

13. Ran, X. et al. Longitudinal plasma proteomics predict phenoconversion to clinically manifest ALS. Nat. Med. 32, 3417–3429 (2026).

14. Kim, W. J. et al. Ten protein panel predicts ALS from plasma with high accuracy. Nat Commun. 17, 11768 (2026).

15. Benatar, M. et al. Prognostic clinical and biological markers for amyotrophic lateral sclerosis disease progression: validation and implications for clinical trial design and analysis. EBioMedicine 108, 105323 (2024).

16. Ju, W. et al. Association of serum Spp1 levels with disease progression in ALS and SBMA. Ann. Clin. Transl. Neurol. 11, 1809–1818 (2024).

17. Lester, D. G. et al. A proteomic signature for prognostic stratification in amyotrophic lateral sclerosis. medRxiv 2026.07. 20.26358511 Preprint at 10.64898/2026.07.20.26358511 (2026).

18. Klimovski, H. et al. Circulating protein profiling identifies prognostic biomarkers in amyotrophic lateral sclerosis. medRxiv 2026.07. 20.26354798 Preprint at 10.64898/2026.07.20.26354798 (2026).

19. Baxi, E. G. et al. Answer ALS, a large-scale resource for sporadic and familial ALS combining clinical and multi-omics data from induced pluripotent cell lines. Nat. Neurosci. 25, 226–237 (2022).

20. Chen, Y. & Zhang, S. AART enables fast and accurate cross-platform proteomic translation. bioRxiv Preprint at 10.64898/2026.06.29.735313 (2026).

21. Barente, A. et al. Systematic comparison of affinity plasma proteomic technologies across multiple cohorts reveals generalizability of proteomic prediction. Nat. Commun. 17, 12066 (2026).

22. Eldjarn, G. H. et al. Large-scale plasma proteomics comparisons through genetics and disease associations. Nature 622, 348–358 (2023).

23. Hollmann, N. et al. Accurate predictions on small data with a tabular foundation model. Nature 637, 319–326 (2025).

24. Strange, A. et al. Circulating gelsolin tracks disease stage in amyotrophic lateral sclerosis across four cohorts. medRxiv Preprint at 10.64898/2026.11.18.26368465 (2026).

25. Sun, B. B. et al. Plasma proteomic associations with genetics and health in the UK Biobank. Nature 622, 329–338 (2023).

26. Grinsztajn, L., et al. TabPFN-3: Technical Report. *arXiv [cs.LG]* Preprint at 10.48550/arXiv.2605.13986 (2026).

27. de Jongh, A. D. et al. Characterising ALS disease progression according to El Escorial and Gold Coast criteria. J. Neurol. Neurosurg. Psychiatry 93, 865–870 (2022).

28. Gaiani, A. et al. Diagnostic and prognostic biomarkers in amyotrophic lateral sclerosis: Neurofilament light chain levels in definite subtypes of disease. JAMA Neurol. 74, 525–532 (2017).

29. Katzman, J. L. et al. DeepSurv: personalized treatment recommender system using a Cox proportional hazards deep neural network. BMC Med. Res. Methodol. 18, 24 (2018).

30. Field, C. A. & Welsh, A. H. Bootstrapping clustered data. J. R. Stat. Soc. Series B Stat. Methodol. 69, 369–390 (2007).

31. Kondepudi, A. et al. Health system learning enables generalist neuroimaging models. Nat Med 32, 2831–2837 (2026).

32. Li, C. et al. Proteomic risk score for early prediction of kidney disease progression in individuals with APOL1 high-risk genotypes. Nat. Med. 32, 1701–1707 (2026).

33. Wang, B. et al. Comparative studies of 2168 plasma proteins measured by two affinity-based platforms in 4000 Chinese adults. Nat. Commun. 16, 1869 (2025).

34. Sissala, N. et al. Comparative evaluation of Olink Explore 3072 and mass spectrometry with peptide fractionation for plasma proteomics. Commun. Chem. 8, 327 (2025).

35. Ibanez, L. et al. Benchmarking of a multi-biomarker low-volume panel for Alzheimer’s disease and related dementia research. Alzheimers Dement 21, e14413 (2025).

36. Uhlén, M. et al. Proteomics. Tissue-based map of the human proteome. Science 347, 1260419 (2015).

37. Limone, F. et al. Single-nucleus sequencing reveals enriched expression of genetic risk factors in extratelencephalic neurons sensitive to degeneration in ALS. *Nat*. Aging 4, 984– 997 (2024).

38. Pineda, S. S. et al. Single-cell dissection of the human motor and prefrontal cortices in ALS and FTLD. Cell 187, 1971–1989.e16 (2024).

39. Calvo, C. et al. The multimodal transcriptional response of denervated skeletal muscle involves regulation of Gramd1 genes impacting muscle size. Proc. Natl. Acad. Sci. U. S. A. 122, e2424246122 (2025).

40. Nicolas, A. et al. Genome-wide Analyses Identify KIF5A as a Novel ALS Gene. Neuron 97, 1268–1283.e6 (2018).

41. Picher-Martel, V., et al. Distinct plasma immune profile in ALS implicates sTNFR-II in pAMPK/Leptin homeostasis. Int. J. Mol. Sci. 24, 5065 (2023).

42. Frakes, A. E. et al. Microglia induce motor neuron death via the classical NF-κB pathway in amyotrophic lateral sclerosis. Neuron 81, 1009–1023 (2014).

43. Wu, C.-H. et al. Mutations in the profilin 1 gene cause familial amyotrophic lateral sclerosis. Nature 488, 499–503 (2012).

44. Conti, A. et al. Increased expression of Myosin binding protein H in the skeletal muscle of amyotrophic lateral sclerosis patients. Biochim. Biophys. Acta 1842, 99–106 (2014).

45. Mòdol-Caballero, G. et al. Specific expression of glial-derived neurotrophic factor in muscles as gene therapy strategy for amyotrophic lateral sclerosis. Neurotherapeutics 18, 1113–1126 (2021).

46. Coulton, J. B. et al. Neurofilament proteoforms in amyotrophic lateral sclerosis are different in cerebrospinal fluid and blood. Ann. Neurol. 99, 857–862 (2026).

47. Ding, D. Y. et al. Plasma proteomic signatures of cellular aging predict human disease. Nat. Med. 32, 2060–2072 (2026).

48. Ticau, S. et al. Neurofilament light chain as a biomarker of hereditary transthyretin-mediated amyloidosis. Neurology 96, e412–e422 (2021).

49. Guan, Y. et al. A survival model generalized to regression learning algorithms. Nat. Comput Sci. 1, 433–440 (2021).

50. Bohl, M., Theus, A., Wissel, D. & Boeva, V. GeneICL: A tabular foundation model for bulk transcriptomics. *arXiv [cs.LG]* Preprint at 10.48550/arXiv.2610.08694 (2026).

51. Craig, E., Zhong, C. & Tibshirani, R. A review of survival stacking: a method to cast survival regression analysis as a classification problem. Int. J. Biostat. 21, 37–51 (2025).

52. Barlow, R. E. & Brunk, H. D. The Isotonic Regression Problem and its Dual. J. Am. Stat. Assoc. 67, 140–147 (1972).

53. Therneau, T. M., Grambsch, P. M. & Fleming, T. R. Martingale-based residuals for survival models. Biometrika 77, 147–160 (1990).

54. Cox, D. R. Regression models and life-tables. J. R. Stat. Soc. Series B Stat. Methodol. 34, 187–202 (1972).

55. Defays, D. An efficient algorithm for a complete link method. Comput. J. 20, 364–366 (1977).

56. Szklarczyk, D. et al. The STRING database in 2025: protein networks with directionality of regulation. Nucleic Acids Res. 53, D730–D737 (2025).

57. Blondel, V. D., Guillaume, J.-L., Lambiotte, R. & Lefebvre, E. Fast unfolding of communities in large networks. J. Stat. Mech. 2008, P10008 (2008).

58. Gene Ontology Consortium. The Gene Ontology knowledgebase in 2026. Nucleic Acids Res. 54, D1779–D1792 (2026).

59. Croft, D. et al. Reactome: a database of reactions, pathways and biological processes. Nucleic Acids Res. 39, D691–7 (2011).

60. Argentieri, M. A. et al. Proteomic aging clock predicts mortality and risk of common age-related diseases in diverse populations. Nat. Med. 30, 2450–2460 (2024).

61. DerSimonian, R. & Laird, N. Meta-analysis in clinical trials revisited. Contemp. Clin. Trials 45, 139–145 (2015).

